# Repeat instability in the male germline shapes human variation

**DOI:** 10.64898/2026.12.13.26369955

**Authors:** Lucas Finot, Cera J. Aex, Yilei Fu, Egor Dolzhenko, Stephen Dorn, Kaitlyn K. Wong, Lucia Ramirez, Bogdan Dolzhenko, Ashkan Pourabhari Langroudi, Anna J. Wood, Isabel Lorenzo, Michelle V. Quach, Tristan Chou, Jason D. Heaney, Jeffrey Rogers, Shaogeng Tang, Thomas X. Garcia, Margaux L. A. Hujoel, Michael L. Eisenberg, Michael P. Snyder, Fritz J. Sedlazeck, Graham S. Erwin

## Abstract

For more than a century, the germline has been thought to be protected from mutation. Nevertheless, pedigree studies reveal that most de novo tandem repeat (TR) mutations phase to the paternal haplotype. This bias suggests that the male germline harbors a pool of potentially transmissible TR alleles whose extent and disease relevance remain poorly understood. We genotyped 1,784,804 TRs in paired blood and sperm from 27 men with long-read sequencing. We detected 803 tissue-specific differences in repeat instability, with sperm more unstable than blood in 83% of differences (667/803). Among the tissue-variable TRs (tvTRs) is a class at which mutation, not inheritance of the father’s allele, is the expected outcome. These tvTRs are highly enriched in the population-variable TRs and pathogenic TRs (odds ratio (OR) = 538 and 101, respectively). At *FGF14*, where GAA expansions cause ataxia, the risk-length allele contracted in sperm in all five carriers. In one father, every DNA molecule genotyped from blood placed the allele in the intermediate-risk range, yet 97% of sperm molecules placed it in the benign range. His son inherited the benign length that matched the father’s sperm, not blood. Thus, the male germline both preserves and reshapes genetic information, generating repeat variation with consequences for disease risk in the next generation.

---

Each of us inherits half of our genome from a single sperm, one of more than a trillion that a man makes in his lifetime. Where examined, the male germline appears to have one of the lowest mutation rates of any tissue; deep duplex sequencing has revealed protection against single nucleotide variant (SNV) and small insertion-deletion mutations in the male germline, relative to blood and other tissues^1–3^. Yet when a child harbors a new, or de novo, mutation—one absent from both parents—nearby inherited variants can trace it back to the parental copy in a process called phasing. About 75% of de novo mutations phase to the paternal genome^4–6^, and while most de novo mutations are neutral and do not change the traits or fitness of an organism, many are deleterious and some are beneficial. The mutations that reach the next generation depend not only on which mutations are possible, but on how often each kind arises^7^.

One class of DNA—tandem repeats (TRs)—mutates at rates that are thousands of times higher than the SNVs most often used to study germline mutation^6,8,9^. TRs are stably inherited until their length exceeds a threshold of 100–200 bp, beyond which the bigger the repeat, and the purer the repeat, the higher its mutation rate^9–11^. Long, pure repeats adopt non-canonical DNA structures—CAG slip-outs and triplexes formed by GAA and GAAA repeats—that are recognized by mismatch repair machinery and can mutate during repair^10,12–14^. TR expansions cause more than 80 human diseases^15^, and while somatic instability is increasingly recognized as a driver of repeat expansion diseases, the prevalence of germline instability is largely unexplored^16–20^.

Germline mutation of TRs is often inferred from the blood of related individuals^6,9,17,21,22^. At the few loci examined directly in sperm, some TRs are more mutable in sperm than in blood from the same man^23–25^.

How faithfully does a man’s blood represent the TRs that can be passed on through his sperm? Across the genome this has been difficult to answer, because most of the TRs that exceed the instability threshold are longer than the ∼150 bp read lengths of short-read sequencing, making the most interesting repeats the most difficult to measure^6,9,17,26^. Long sequencing reads span these large repeats, and their high accuracy allows us to go beyond consensus calls to study repeat lengths in individual DNA molecules. Here we use long-read whole genome sequencing to quantify TR variation in 27 men. We profile TRs at an individual read level in sperm and compare the distributions of repeat length to those in blood, which is often used as the reference, inherited length in genetic studies. Finally, we compare tissue-variable TRs (tvTRs) to those that vary in pedigrees and populations, and to traits and disease.

## Blood–sperm differences at TRs

To investigate the dynamics of TR variation in the male germline, we sequenced whole blood and semen, collected on the same day, from 27 healthy adult men (20-70 years old, median 35 years), including a father and his sons (**Fig. 1a**). To ensure heritable sperm was investigated without somatic cell interference, a swim-up assay was performed on 19 of the 27 semen samples to isolate motile, viable, sperm prior to sequencing; the other 8 samples were processed as bulk semen. No significant difference was found between the motile and bulk samples after controlling for processing batch effects (**Extended Data Fig. 1a,b**; *P* = 0.58, 0.33 and 0.51 for total change rates, reads off blood, instability difference). Whole blood and motile sperm or bulk semen, as described above, from all individuals were sequenced with Pacific Biosciences (PacBio) HiFi whole-genome sequencing to a median genome-wide depth of 62× and 73× for sperm and blood respectively (**Extended Data Fig. 1c,d**; Supplementary Table 2).

**Fig. 1.**
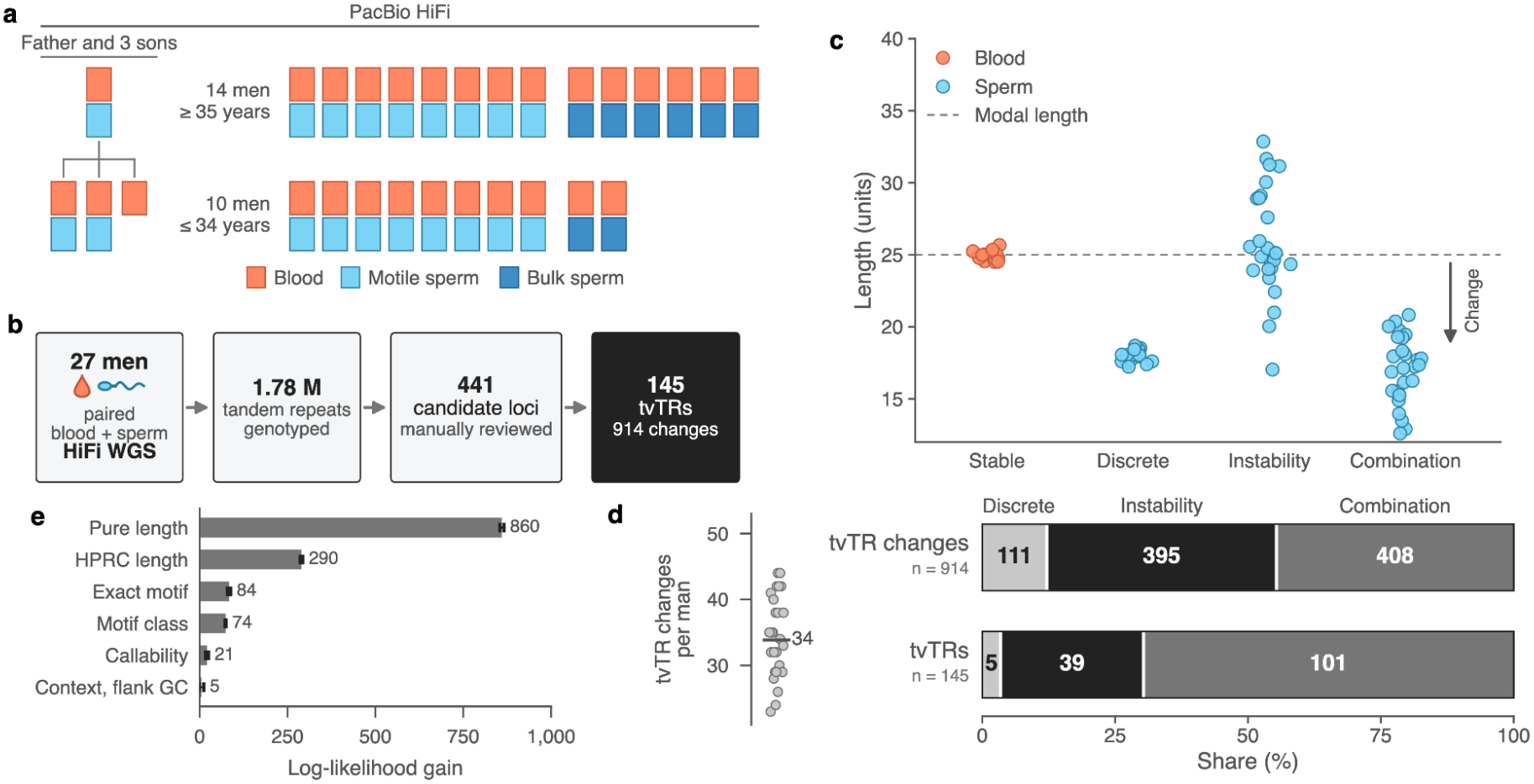
Blood–sperm differences at TRs bias towards instability and follow repeat length. **a**, Sperm (blue) and blood (orange) of 27 men sequenced with PacBio HiFi, split by age and sperm sample type. This cohort includes a father and three sons. Blood but not sperm for the third son (son C) was analyzed, and he is not counted among the 27 men. **b**, Paired blood and sperm were sequenced with PacBio HiFi WGS for all men in our cohort. TR reads were sequentially subset and manually reviewed (blinded) to reach a final callset of 145 tvTRs (filled box). **c**, Schematic of reads for each change class: one tissue shifted (discrete), broader at the same center (instability) or both (combination). One dot represents one read, and the dashed line represents modal blood length. **d**, Left: tvTR changes per man. The bar shows the mean. Right: tvTR changes by class, as share of changes (*n* = 914) and tvTRs (*n* = 145). A locus is discrete or instability when every change across men exhibits that change, otherwise combination. **e**, Predictors of tissue-specific changes as held-out log-likelihood gain of each factor in a two-part model (whether a locus changes; which allele), summed over 127,121 loci, 5 × 5-fold cross-validation (1,086 changed alleles, 145 tvTRs). Value is mean gain summed over loci and error bars are standard deviation. Pure length, longest uninterrupted tract of the repeat motif; HPRC length, median and 99th-percentile allele length across 256 Human Pangenome Reference Consortium (HPRC) genomes; callability, QC share and reads; context, non-pure sequence and flank GC.

The Adotto catalog of 1,784,804 TRs^27^ was used with TRGT^26^ for TR genotyping. Our final analysis subset of 164k TR loci prioritized regions based on population variability and regions with candidate functional association (**Extended Data Fig. 1c**); due to high levels of noise, homopolymers and dinucleotide repeats were dropped from the analysis (**Extended Data Fig. 1c,e**, Methods). Classic TR de novo callers were designed for intergenerational changes, which have characteristic clean shifts. To identify more changes than simple whole length differences, we created a novel TR caller built on top of TRGT output to find both variation in TR stability and repeat length (Methods). Across genotyped tandem repeats, 99.5% of them agree between sperm and blood within one unit, suggesting that sequencing of TRs performed here is indeed high fidelity.

Across the 27 men in our cohort, we found 914 total differences between matched blood and sperm alleles (hereafter, allele pairs) at 145 TR loci (**Fig. 1b**). We refer to these loci as tissue-variable TRs (tvTRs) and to the differences as tvTR changes. These tvTR changes were classified into three categories: discrete changes, characterized by a shift in modal length; instability changes, characterized by within-allele variation in per-read repeat length quantified as haplotype instability index (HII); or combination changes, showing both (**Fig. 1c**, see Methods). Instability dominated the set of tvTR changes: 88% (803/914) of changes consisted of a difference in HII between the two tissues, of which 51% (408/803) also exhibited a discrete shift (**Fig. 1d**). Pure discrete shifts with no change in instability between the two tissues were rare, accounting for only 12% (111) of all changes (**Fig. 1d**).

Initially suspecting these instability shifts to be technical noise, we looked to validate them through both orthogonal sequencing technologies and independent sample collections. For six paired samples, we sequenced DNA from the same collection with Oxford Nanopore (ONT) sequencing in addition to the original PacBio to ensure platform-specific errors weren’t driving variation (**Extended Data Fig. 2a**). Additionally, we sequenced two independent semen samples from one individual, collected 1 week apart, to examine the effect of sample variation and independent sequencing preparations. The orthogonal ONT sequencing confirmed the enrichment of instability in sperm at tvTRs (**Extended Data Fig. 2b**), and the PacBio replicates showed strong agreement in tissue instability with ρ=0.89 (95% CI 0.75–0.96, 41 loci) on HII on matched alleles (Spearman’s rank correlation, **Extended Data Fig. 2c**). In discrete changes of 2 or more repeat units, ONT sequencing and replicate PacBio collections confirmed 45/47 and 12/13 changes respectively (**Extended Data Fig. 2d,e**).

Tissue specific changes were primarily associated with the length of the pure TR segment (+860 held-out log likelihood gain, LL). TRs that are expanded in the reference panel of HPRC long-read sequences contribute an additional 290 LL, followed by motif class (i.e. homopurine, AT-rich) and exact motif (74 LL and 84 LL, respectively) (**Fig. 1e**). Other factors putatively associated with TR instability such as flanking GC content, DNA methylation, and genomic context did not have a significant effect (**Extended Data Fig. 2f**).

## Higher instability in sperm

To determine the relationship between TR length and blood-sperm differences, we first assessed the relationship between length and instability within one tissue. De novo motif discovery was performed across all individuals at candidate loci to identify motifs missing from the catalog (MotifScope)^28^. This strengthened the relationship between HII and length (ρ = 0.63 versus 0.43, Spearman’s correlation; **Extended Data Fig. 3a**), as did trimming TR regions down to the longest pure tract of the dominant motif (ρ = 0.78 versus 0.64, Spearman’s correlation; **Extended Data Fig. 3b**). Interruptions in repeat tracts shorten the effective pure length, complicating the relationship between number of repeat units in the region and shift frequency if not accounted for (**Extended Data Fig. 3c,d**). Using this stringent measure of pure lengths, we found that the frequency of blood-sperm allele pair changes increased sharply with length, reaching approximately 1 in 3 loci in the longest bins (**Fig. 2a**). Resolving motif identity and accounting for interruptions also revealed distinct length-dependent patterns across motif groups, with AT-rich repeats showing tissue-specific changes at shorter lengths, followed by homopurine repeats (**Extended Data Fig. 3e**).

**Fig. 2.**
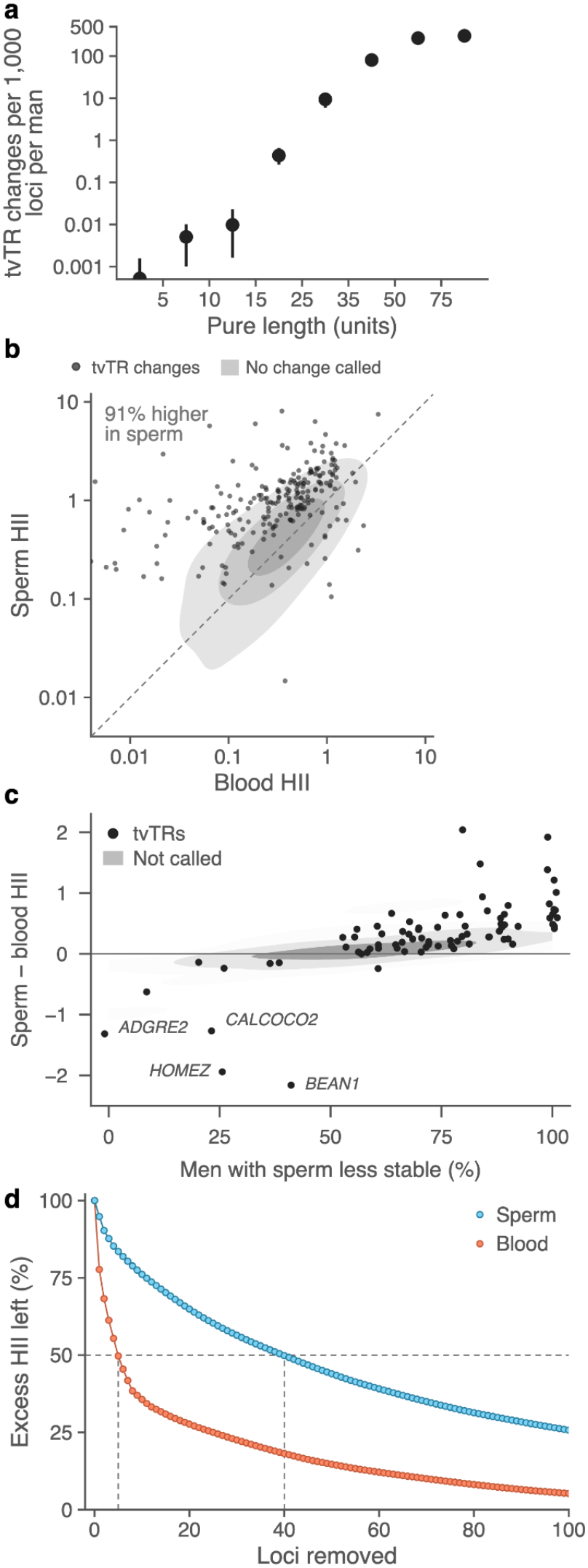
Sperm instability bias dominates the callset. **a**, Frequency of changes between tissues rises with pure tract length. tvTR changes (*n* = 914) per 1,000 loci per man(log scale), by blood pure length. Error bars represent 95% CI, bootstrap over loci. **b**, Sperm HII against blood HII at equal consensus length. Dots are tvTR allele pairs with HII > 0 in both tissues (257 pairs; 87 loci). The density of length-matched pairs with no change called at the same loci is shaded grey. Ratio of median sperm/blood HII is 2.49 (95% CI 2.02–3.22, bootstrap over loci); for men with no change called this ratio is 1.20 (0.93–1.48). **c**, Change recurrence with instability difference. Loci where ≥5 men with ≥30 repeat-unit allele length differ between tissues (*n* = 235) plotted as mean difference between sperm and blood pure-block HII against proportion of men with sperm HII greater than blood. Density of loci that are not tvTRs shaded grey. Highly blood-unstable loci named. **d**, Tissue HII excess left as largest-effect loci are removed at allele pairs longer than 30 repeat units (3,554 pairs, 626 loci); per locus, summed (sperm − blood) HII. Excess HII corresponds to the proportion of loci with higher HII for the respective tissue (sperm 432 loci, blue; blood 192, orange).

With a relationship of length and instability established at our TR loci, we next compared instability behavior differences between blood and sperm by looking at matched-length allele pairs. Across all instability changes, sperm was the more unstable tissue in 83% (667/803), and at 89% (119/134) of loci. Of the 257 matched-length pairs with only instability differences, 90.7% (233/257) had higher HII in sperm, with an average 2.5-fold increase (95% CI 2.02–3.22) across all pairs (sperm to blood HII median ratio of 0.95/0.38; **Fig. 2b**). To isolate the length effect on sperm instability bias from variation between loci and between individuals, the shorter allele at heterozygous loci was used as a control. Increases in length differences between the long and short alleles showed a monotonic increase in difference in instability while the shorter allele stayed comparatively stable. This difference was larger in sperm than in blood, where allele pairs separated by 50 units showed an average HII of 2.8 in sperm versus 2.1 in blood (**Extended Data Fig. 4a**).

The sperm excess at tvTRs is concentrated in reads ≥2 repeat units from the tissue modal lengths. These changes show an average 11.2 reads per 100 in sperm more than blood (95% CI 7.8–14.5), whereas one motif unit off was roughly even, with only 0.05 reads per 100 more in sperm (**Extended Data Fig. 4b**). This bias holds across all eligible pairs genome wide, with sperm higher share climbing to 66% of pairs above 50 units (95% CI 61–71%; **Extended Data Fig. 4c**).

To investigate whether this sperm bias was enriched at specific loci, we examined loci where at least five men showed allele pair instability differences and had a pure repeat length of at least 30 units. Consistently, instability was higher in sperm across men at these loci, with 73 of the 82 tvTRs showing higher sperm HII in a majority (>50%) of men (**Fig. 2c**). At 17 of these loci, at least 90% of men had higher sperm HII, compared with only two loci in blood (**Fig. 2c**). Additionally, the bias toward higher sperm TR instability was largely motif-agnostic (**Extended Data Fig. 4d**). Across tested loci, excess blood instability was highly concentrated at a few loci. Removing just 5 blood-dominant loci (2.6%) accounted for half of the excess blood HII, whereas the same proportion of excess sperm HII was carried by 40 sperm-dominant loci (9.3%, **Fig. 2d**). These blood-dominant exceptions included loci previously identified as unstable in blood in large biobank studies (**Fig. 2c**)^17^.

## Shorter repeats in sperm

We sought to discern which tissue changed from the inherited length—is a shorter allele in sperm attributed to sperm contraction or blood expansion? We needed to establish whether discrete changes between blood and sperm are a series of small steps or single early post-differentiation shifts. The key signals of early lineage mutations are clean whole-unit jumps or notable second peaks in repeat length within one tissue, as seen in father-to-son transmissions (**Extended Data Fig. 5a,b**). In contrast, a series of progressive steps would appear as a broader distribution combined with a modal shift (**Extended Data Fig. 5c,d**). Comparing our tvTR changes to data simulated under these different scenarios, 98.5% (572/581) of pairs with modal shifts were consistent with a stepwise process (**Extended Data Fig. 5e**). These results are consistent with the stepwise model of changes in repeat length that have been observed in biobank-scale analyses as well as analyses of somatic instability in pathogenic repeat expansions^16,17^.

Since a stepwise model best fits identified changes, we treat the broader tissue as the one which has moved relative to the inherited length. Applied to our data, this model calls blood the moving tissue at loci that are unstable in blood genomes from ∼900,000 biobank participants^17^. One example of this concordance is in the (AAAG)*n* repeat in *ADGRE2*, one of the loci with the highest blood instability found in the UK Biobank (**Fig. 3a,c**)^17^. Our cohort’s father and two sons all carry long (66–68 units) and highly unstable (HII 4.09-4.77) repeats at this tract in blood. However, the sperm lengths are a consistent 59 repeat units and significantly more stable (HII 0.50-0.74) across all three individuals (**Fig. 3a**). This dynamic of a short stable sperm length and expanded unstable blood is consistent with the described blood-expansion behavior of this locus in biobank samples^17^. Across the four loci with established age-associated blood instability in biobanks, 36/45 changes of 2 or more repeat units showed higher instability and longer lengths in the blood (mean HII 4.6 in blood vs 2.1 in sperm), consistent with the model of blood as the moving tissue relative to a more stable germline (**Fig. 3d**).

**Fig. 3.**
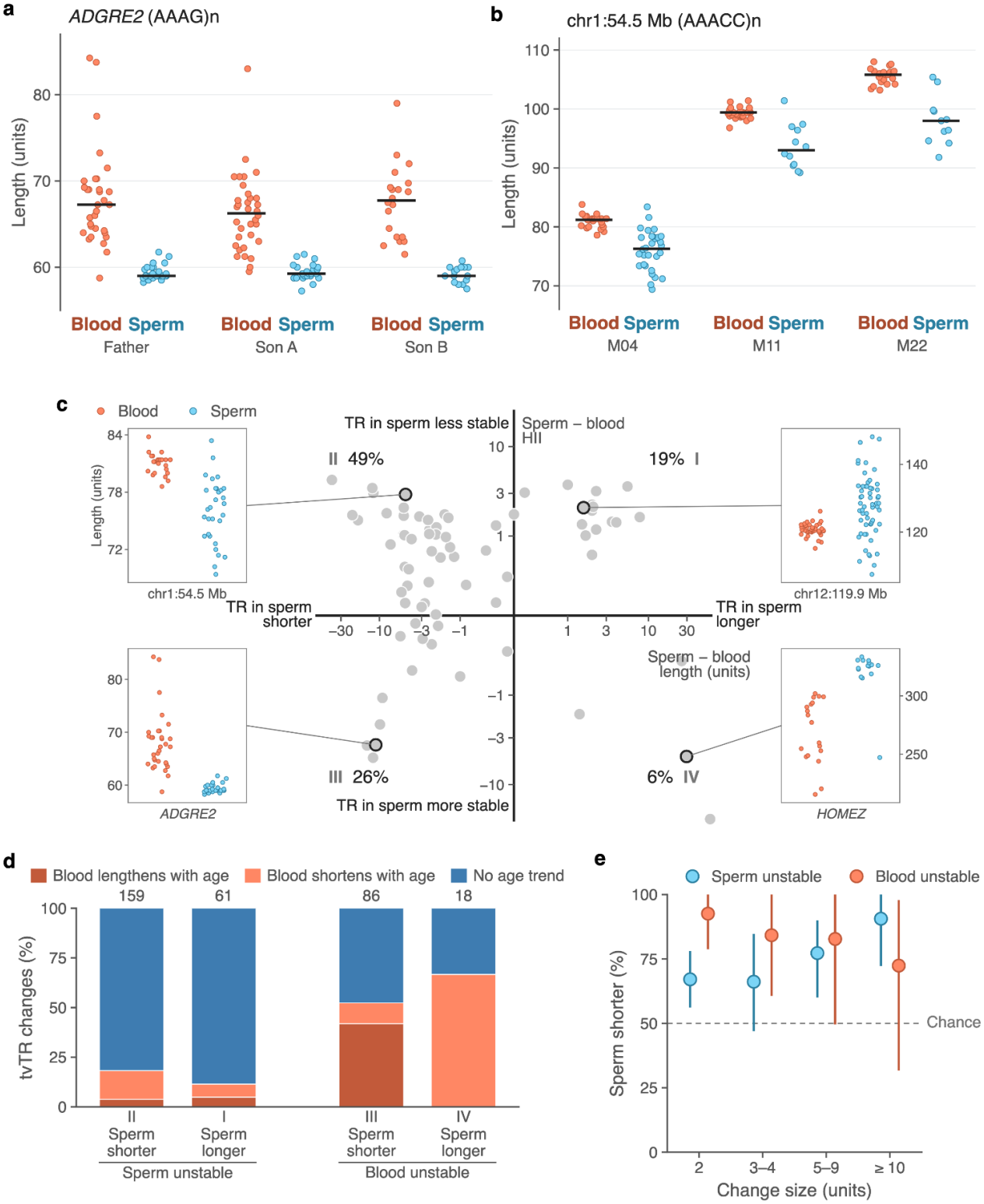
Sperm is often the shorter and more unstable tissue, and blood age-associated changes are the minority. **a**, Allele pairs of a blood-unstable AAAG repeat (orange) in the *ADGRE2* gene compared to the sperm-stable allele (blue). Median read length represented as a bar. **b**, Allele pairs of a sperm-unstable (blue) chromosome 1: 54.5 Mb AAACC repeat compared to the blood-stable allele (orange). Median read length represented as a bar. **c**, Loci with a length change ≥2 units (*n* = 73) quantified as stability difference and length difference between tissues. Quadrants labeled I-IV with percentage of total length changes (*n* = 324) that fall within each quadrant. Representative allele pairs for one locus in each quadrant (chr1:54.5 Mb (AAACC), *ADGRE2* (AAAG), chr12:119.9 Mb (GAGAGG), *HOMEZ* (TATTT)) called out. **d**, Proportions of changes represented in **c** with age-associated instability in blood from biobanks^17^. **e**, Proportion of changes with the sperm repeats shorter than paired blood, separated by size of modal shift and tissue with higher HII. The bar represents 95% CI, bootstrapped over loci.

With this stepwise process in mind, we investigated loci not captured by biobanks alone–those where sperm harbors higher instability. Across all 324 changes with a modal shift of ≥2 units, 49% (159/324) have sperm TRs shorter and more unstable than paired blood (**Fig. 3c**, quadrant II). For example, an (AAACC)*n* locus on chr1 shows no age association in biobank blood, which our data corroborates with low levels of blood instability (**Fig. 3b**). However, 10/12 individuals with changes at this locus show shorter sperm TRs with notably increased HII, consistent with the idea of sperm as the moving tissue here (**Extended Data Fig. 5d**). Of the 220 changes with higher HII in sperm (**Fig. 3c**, quadrants I & II), 84% (184/220) had no established age trend in biobank data, suggesting the emergence of a class of loci where sperm is the moving tissue (**Fig. 3d**). In addition to the general trend of sperm TR contraction, these sperm-shifting loci’s share of apparent contraction rises from 67% at 2 unit changes to 91% of shifts of 10 or more units (29/32), a trend not shared in blood loci (**Fig. 3e**). Sperm shares a diffuse bias towards contractions, with large changes almost exclusively contracting, whereas blood shows a general trend of expansion but starts to present more contractions when it gets highly unstable.

Given the tendency for sperm contraction, how are these dynamics realized within population context? Almost all (98%, 195/199) of the changes we see fall at or above the median lengths found in the 256 HPRC reference TRs (TRExplorer)^29^. A multimodal distribution of lengths occurs at nine of the ten most recurrently shifting loci; 84% (76/91) of changes at these repeats were in the upper mode (**Extended Data Fig. 6a**). Of the allele pairs in the top 5% of their locus’s lengths in the HPRC distributions, sperm was the shorter tissue in 59 of 76 (78%) (**Extended Data Fig. 6b**). Sperm TRs were also shorter regardless of unstable tissue, indicating a trend of contractions in sperm (unstable, shorter TRs in sperm) and expansions in blood (unstable, longer TRs in blood) (**Extended Data Fig. 6c**). In pedigrees, transmitted TR changes have been shown to contract at longer alleles, and expand at shorter repeats^8,30^, shepherding the population distribution toward a stable median. The shorter and more unstable sperm alleles relative to blood at our long repeats are consistent with intergenerational shifts seen towards population medians in pedigrees (**Fig. 4c**).

**Fig. 4.**
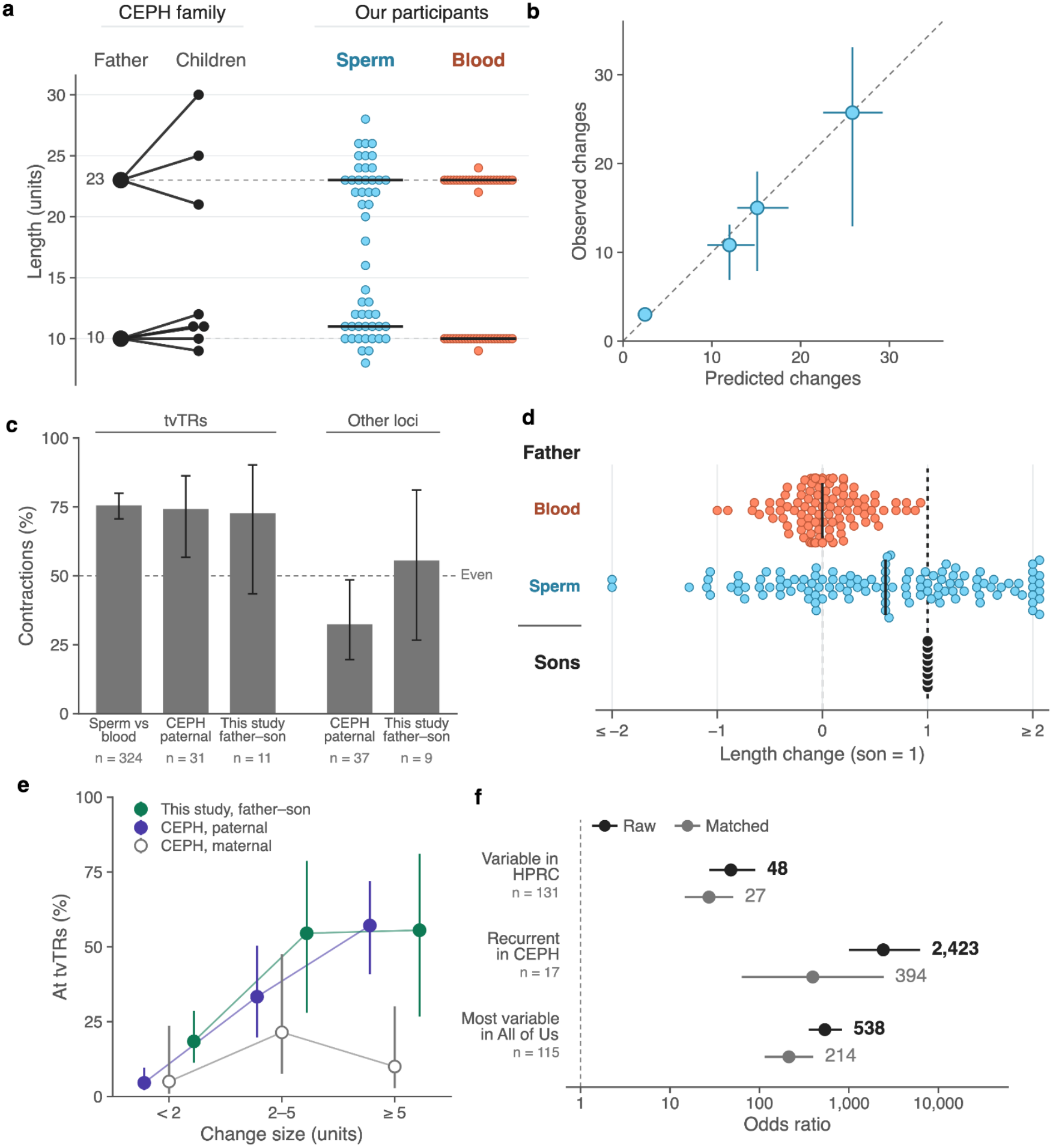
Sperm TRs of fathers explain intergenerational changes. **a**, CEPH family LINC03021 transmitted changes compared to sperm repeat distributions from men in our cohort with matched blood length to the father (CEPH K1463, father 2209)^9^. **b**, Predictive ability of sperm from men with matched-length blood alleles in our cohort for transmission of changes in the CEPH K1463 family^6^ (*n* = 16 loci). **c**, Inherited changes at tvTRs are mostly contractions; *n* = total number of changes of ≥2 repeat units. **d**, Sons inherit repeat lengths from their father’s sperm, not blood. Eight transmissions of ≥2 repeat units between father and any son, scaled to show son’s blood allele as 1 and father’s blood allele as 0. **e**, Proportion of inherited changes that overlap with our tvTRs, by size of transmitted change and haplotyped parent of origin (*n* = 131/33/35 (CEPH paternal), 20/14/20 (maternal), 76/11/9 (father–son)). **f**, Enrichment of tvTRs at established variable or pedigree-recurrent repeats^6,29,31^ (145 tvTRs against 164,369 regions), matched on pure-length decile × motif unit length.

## Repeat lengths inherited from sperm

Aside from within-man variability, sperm specific instability and shifts in length could explain heritable TR variation. Historically, heritable TR variation has been investigated with deep sequencing of multigenerational pedigrees, but this work is limited to inferring germline behavior from blood TR activity alone. In fact, a recent look into the CEPH 4-generation pedigree theorized germline instability facilitated mutation at a hypermutable variable number tandem repeat (VNTR): 7 of 8 paternal transmissions mutated from the father’s blood alleles in one generation^6,9^. At the same locus, we look at individuals with matched blood lengths in our cohort and see a highly stable repeat, with only 4% or 6% of reads different from the consensus (short and long allele, respectively, **Fig. 4a**). However, 74% of the paired sperm reads align off the consensus for both short and long alleles, with a distribution that explains the inherited lengths observed in the CEPH pedigree (**Fig. 4a**). Similarly, sperm distributions from men in our cohort at 16 recurrent loci can be applied to blood genotypes from the four fathers in the CEPH pedigree to accurately predict the number of transmitted changes (**Fig. 4b**). When this prediction is performed with shuffled genotypes or shuffled loci, removing correlations between allele length or locus with number of intergenerational changes, the prediction error rises from 1.9 to 12 or 8, respectively (**Extended Data Fig. 7a**). Of the recurrently mutating loci uncovered in the CEPH pedigree present in our catalog, 65% (17/26) are tvTRs (**Extended Data Fig. 7b**).

Of those without a call due to absence in our catalog, large motifs, or failing to reach significance in one individual, 7 of the 9 that could be measured showed instability in at least one man (**Extended Data Fig. 7b**). Worried that the caller struggles with larger motifs, we pooled reads at 17 recurrent loci with motifs ≥7 bp; 3 of them showed enrichment of sperm instability after correction (**Extended Data Fig. 7c**). With higher depth (**Extended Data Fig. 7d**), a larger cohort (**Extended Data Fig. 7e**), or better handling of large motifs, these changes may have been captured by our pipeline.

Sperm variation more consistently explains the transmitted genotype when intergenerational changes are investigated in the father and his three sons in our cohort. Across 49 transmissions of ≥ 2 units, a median 8% of sperm reads reached the son’s genotype, compared to only 3% of blood reads. In the 8 transmitted changes at the subset of loci where there is no known blood age effect and the father shows increased sperm instability, 38% of the father’s sperm reads reached the consensus length in the son’s blood, while only 1% of the father’s blood reads reached the same threshold (**Fig. 4d**). Across our cohort, these intergenerational changes often recur in allele pairs of individual men (**Extended Data Fig. 8a**). In general, changes throughout the cohort are shared by more men than expected by chance, both among automated calls before review and among tvTR changes (**Extended Data Fig. 8b**). This recurrence is also related to pure length: the TR loci that have recurrent changes across men tend to be longer than those appearing in one or few men (**Extended Data Fig. 8c**). Additionally, our recurrent changes were enriched for intergenerational changes, even more so than the set of variable loci in the HPRC reference (**Extended Data Fig. 8d**).

Next, the contraction patterns at tvTRs were compared to those found in pedigrees. At our 324 changes with a modal shift of ≥2 units, our men had a contraction in sperm rate of 76% (245/324), the same loci in the pedigree contracted 74% (23/31) of the time, and 73% (8/11) in our father and sons (**Fig. 4c**). For pedigree changes at loci that are not tvTRs, the corresponding rates were 32% (12/37) and 55% (5/9) (**Fig. 4c**), highlighting the consistency in tissue specific behavior across pedigrees. Additionally, tvTRs overlapped 57% (20/35, OR 28, 95% CI 10–80) of paternal changes 5 units or greater in contrast to only 5% (6/131) of paternal changes smaller than two units, and 10% (2/20) of large maternal changes, suggesting that larger changes at these loci in pedigrees may be characterized in the male germline (**Fig. 4e**). In addition to enrichment of tvTRs at recurrent CEPH intergenerational transmissions, we also see enrichment in sets of population-variable TR loci, most strongly in All of Us (OR = 538; **Fig. 4f**).

## Disease-associated TRs

Though tvTRs are highly unstable and underlie population and pedigree variation, the biological and functional relevance is equally important to consider. Divergent TR dynamics between blood and sperm have been demonstrated in monogenic TR expansion disorders for decades^25,32,33^, particularly in Huntington’s disease and fragile X syndrome. More recently, TR variation at particular loci across the genome has been linked to complex disorders such as autism spectrum disorder (ASD)^34^ and schizophrenia (SCZ)^35^. Though our cohort of sperm and blood comes from men clinically unaffected by TR-related disorders, we investigated the tissue specific behaviors at healthy lengths of known or associated disease loci. The tvTRs were strongly enriched for monogenic disorder-associated (OR = 101), ASD-associated (OR = 194), and SCZ-associated TRs (OR = 133) even after controlling for length, motif, and variability in HPRC (ORs of 12.9, 9.0, and 6.7, respectively) (**Fig. 5a**). However, all loci, regardless of disease association, had observed HII matching expected HII and had similar proportions of changes (**Extended Data Fig. 9a,b**). Of the five tvTRs at pathogenic loci, three are pentanucleotide repeats, and at RFC1 2 of 3 changes are on AAGGG (pathogenic-motif) alleles (Supplementary Table 1); this motif-specific pathogenicity is a known characteristic of pathogenic pentamer TRs^36–39^. Additionally, motif-specific differences in population distribution are known, though we did not find significant variance of instability across disease and non-disease pentamer motifs (**Extended Data Fig. 9c**).

**Fig. 5.**
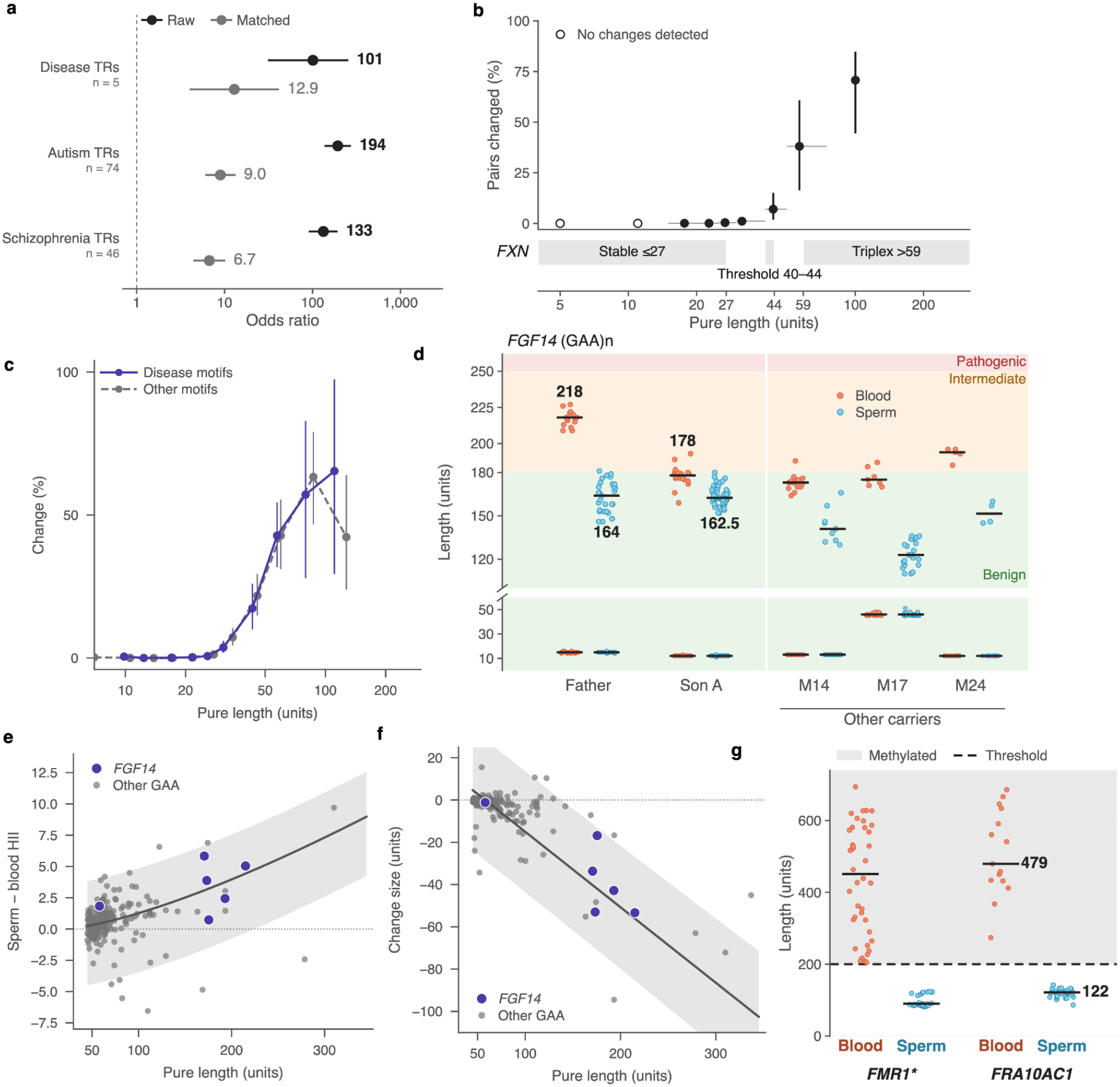
Changes at disease-associated TRs are not unique. **a**, Enrichment of tvTRs at disease-associated TRs (145 tvTRs against 164,369 regions), raw values or matched to length, motif, and HPRC variability^29^. **b**, Proportion of allele pairs with any change at GAA repeat loci (56,517 pairs, 2,098 loci) against established frataxin (*FXN*) length thresholds of instability^40–42^. Horizontal bars represent length bins, and vertical error bars are 95% CI, bootstrap over loci. **c**, Proportion of locus–man pairs with a tvTR change vs blood pure length, by motif classification. **d**, Allele pairs with an expanded (>180) GAA repeat in *FGF14*. Benign (<180 repeat units), intermediate (180-249), and pathogenic (≥250) thresholds depicted as colored bands^43–45^. **e**, Sperm − blood HII difference with pure GAA length for allele pairs at 46 non-disease GAA loci with ≥45 units (212 pairs, 27 men). The line is the sperm fit minus the blood fit, and grey shading is 95% range of the non-disease pairs. Dark blue dots are *FGF14* alleles of the men in d, plus a shorter allele. **f**, Change size (sperm − blood, units) with blood pure length for the pairs in **e**. Straight-line fit; grey shading is 95% prediction range. **g**, Comparison of *FRA10AC1* and *FMR1* TR sperm-blood dynamic, only long-allele reads shown (blood *n* = 15, sperm *n* = 37). *FMR1* length distributions simulated from Southern blot (blood) and PCR (sperm) sizes^33^. Methylation threshold displayed as a dashed line at length = 200 repeat units.

We next wanted to apply established knowledge of disease-causing TRs to better resolve if per-motif and per-locus trends are unique to disease context or persistent across healthy TRs. No significant difference in the threshold where tissue specific changes arise was seen when comparing disease-associated motifs to non disease associated motifs, suggesting that this instability is not unique to disease motifs (**Fig. 5c, Extended Data Fig. 9d**). Similarly, the disease loci do not exhibit behavior significantly different from other repeats of the same motif, noting that few of these disease loci reach past ∼25 repeat units in length in our healthy cohort (**Extended Data Fig. 9b,e**). In addition to direct comparisons of disease and non-disease associated loci, we examined the relationship between S1-END-seq signal (a measure of single-stranded DNA (ssDNA) such as triplex formation at long, disease-associated GAA TRs)^14^ and DNA methylation (associated with expanded CGG repeats and subsequent silencing of vital genes). No enrichment of S1-END-seq signal occurred at tvTRs, and no difference in 5-methylcytosine (5mC) density occurred between paired alleles matched for CpG density (**Extended Data Fig. 10a**). DNA methylation is correlated with repeat length, more strongly in sperm than in blood (**Extended Data Fig. 10b**), with the enrichment of 5mC stronger in sperm closer to the repeat, and difference between the tissues leveling out with distance from the TR itself (**Extended Data Fig. 10c**).

Though several repeat expansion disorders, such as Friedreich’s ataxia (FRDA), are caused by large GAA expansions, (GAA)*n* TRs appear throughout the genome. As pure GAA length passes the threshold for triplex formation seen in FRDA literature, the rate of tvTR changes climb from 1.1% (10/912) at 30–40 repeat units to 71% (29/41) at 75 or more units (**Fig. 5b**). In 109 of 121 (90%) tvTR changes at (GAA)n loci, sperm is the more unstable tissue; however, 62% (13/21) of calls below the somatic instability onset of 42 repeat units in FRDA^42^ are instability-only, and sperm-shorter calls appear only as the TR lengthens: making up 47% (28/60) at 42–74 repeat units and 81% (29/36) at 75 or more. However, triplex DNA formation does not solely account for change thresholds, as S1-END-seq signal of ssDNA rises well before the tissue specific changes at homopurine TRs, and AT-rich TRs show no signal in this assay (**Extended Data Fig. 10d**).

The fragile X syndrome (FXS) expanded CGG in *FMR1* provides a second comparison. None of our men carry the expanded repeat at *FMR1*, but one of our men has an expanded *FRA10AC1* repeat that closely mirrors it. Both loci harbor CGG repeats in the 5′-UTR of an established fragile site and become methylated past 200 CGG repeat units in the blood and, in the case of FXS, the affected nerve tissue^46,47^. Similar to the *FMR1* repeat, we see methylation at the expanded (CGG)*n* TR in blood, but we also see significantly shorter repeat length in sperm: 479 vs 122 repeat units, respectively (**Fig. 5g**). This much shorter and unmethylated sperm TR is a pattern of behavior established in *FMR1*^33^ but not yet shown in *FRA10AC1*. Though not currently disease associated, this TR suggests that this germline behavior is either not something unique to disease context, or a potential candidate disease causing repeat.

None of the men in our cohort carry fully penetrant, pathogenic-length expansions at monogenic disease loci. However, some do carry alleles with an intermediate risk of disease. At the (GAA)*n* repeat in *FGF14*, associated with SCA27B^44^, the repeat length is stable in blood across decades, allowing us to use blood as a reference and ask how repeat length changes in sperm^48^. Five of our men carried an allele above or just below the intermediate-risk threshold of 180 repeat units^43^ in the long allele of their blood (**Fig. 5d**). Across men, we consistently observed large contractions in sperm (mean 38 units shorter, range 16–54) (**Fig. 5d**). The father in our cohort harbors an intermediate-risk-length allele of 218 units in blood, which dramatically contracts in sperm, leaving 97% of sperm reads below the intermediate risk threshold of 180 repeat units. This contracted length is seen in the blood of the son who inherited this allele (**Fig. 5d**). Despite the disease relevance of this paternal contraction of the GAA repeat in *FGF14*, this is a pervasive pattern across GAA repeat loci. The *FGF14* repeat falls within the tail of all changes at long (≥45 repeat units) GAA loci, both for sperm-biased instability (**Fig. 5e**) and for the contraction behavior in sperm (**Fig. 5f**). In the context of long, benign GAA TRs, the repeat in *FGF14* follows the overall motif- and length-defined behavior, rather than a unique disease-associated signature; this implies that pathogenic TRs simply occur at the wrong length, in the wrong place and do not require targeted study for depth of knowledge.

## Discussion

This paired tissue analysis of blood and sperm with long-read whole genome sequencing identified pervasive variation at TRs in the male germline. These findings reveal that (i) large, paternally transmitted changes at TRs are often caused by instability in the germline, not discrete shifts in length; (ii) germline instability correlates strongly with the length and purity of repeats, followed by motif class; (iii) TRs in sperm are often less stable than blood and contract from the inherited length; and (iv) the TR instability described here uncovers repeat instability behavior that mimics the behavior of pathogenic TRs and provides a framework to study the behavior of pathogenic TRs in healthy cohorts.

Variation at TRs is one of the largest sources of sequence variation in the human genome^49^ and has been shown to originate paternally using large pedigrees^6,9^. In this study, direct examination of the male germline itself revealed a class of germline-unstable TRs. These unstable alleles are measurable distributions in the sperm, which are not properly represented by their matched blood consensus genotypes. These tvTRs are characterized by long, uninterrupted repeat tracts, greater instability and a bias towards contractions in sperm, as well as recurrent behavior across individuals. This TR contraction in sperm, seen in 76% of all length changes ≥2 units and almost exclusively falling above population medians, agrees with pedigree studies which show tandem repeats are held in balance: longer alleles tend to contract and smaller alleles tend to expand in subsequent generations^8,30^.

The implications of our findings extend beyond an explanation for population variation at TRs. Across TR loci associated with disease and those that are not, we find consistent differences between blood and sperm. Though disease-associated TRs are much rarer than those exhibiting changes in the male germline, patterns of variation hold across these loci. This suggests a behavior inherent to TRs at large and not unique to disease-associated loci particularly, opening opportunities for deepening understanding of rare disease TR dynamics within larger healthy cohorts. Any TR regions that share motif and length harbor a potentially predictable pattern of mutation in the male germline, including TRs that have no functional associations.

Despite its many benefits, there are limitations to our approach. Highly accurate long-read sequencing is still several times more expensive than short-read sequencing, which limits read depth and the number of participants. We do not have confidence in single-read calls at dinucleotide or homopolymer motifs, which are common in the short-read eSTR catalogs used to build our analysis set. Instability that is present in sperm and blood to similar degrees would be missed. The transmission analysis was limited to one large family pedigree and a separate analysis of a father and his three sons. Despite these limitations, our data reveal that long TRs are rich in genetic diversity that is hard to characterize with short reads. As costs decrease and cohorts broaden, analyses at higher depth across tissues and with long-read sequencing will improve our understanding of dynamics at these highly mutable regions of the genome.

TR instability in the male germline, a tissue seemingly protected from SNVs and small indels^1–3^, prompts investigation into both the determinants of tissue-specific repeat instability and the origins of genetic variation transmitted across generations. Mice on high-fat diets have increased mutation in homopurine repeats, including in the testes^50^. Whether environmental exposures can trigger similar changes in variation at TRs in the human germline is a question for future research. If mutations in the male germline are so common that nearly every man carries a long, instability-prone repeat, then selection can happen within an individual, rather than at the level of a population. Given that TRs are significantly longer in humans than other primates^51,52^, the variation curated within individuals by repeat instability at long TRs may represent a form of genetic variation—and perhaps evolvability^53^—that is specific to the human lineage. The extent of instability in the human male germline makes it a potent, understudied source of variation that shapes each of our genomes.

## Methods

### Participants, samples and sequencing

#### Participant recruitment

Informed consent was obtained from all twenty-eight males enrolled in this study according to approved human subjects protocols from the Institutional Review Boards (IRBs) of Stanford University (protocol 62077) and Baylor College of Medicine and Affiliated Hospitals (protocol H-55662), and the study was conducted in accordance with Health Insurance Portability and Accountability Act (HIPAA) Privacy Rules. Informed consent included the publication of research data and deposition of coded genetic data (Data availability). Participants were between the ages of 20 and 70 years old (median age 35), and none reported cancer diagnosis or chemotherapy treatment, history of smoking, or previous tandem repeat expansion disorder diagnosis. The paired cohort included one father and two of his sons; a third son (son C) provided only blood for the transmission analysis. One man provided two semen samples collected 1 week apart, which were prepared and sequenced as independent samples. Both sequencing runs were pooled for comparison against blood but were retained separately for replicate analysis.

#### Sample collection and DNA isolation

Semen samples were collected by the study participant and transported to the sample collection center within 45 minutes, where the blood sample was drawn in EDTA-coated vials and aliquoted before storage at −80 °C. Motile sperm were collected from whole semen immediately upon sample drop-off to prevent sperm degradation by seminal proteases. Briefly, 1 mL of semen was underlaid beneath 7 mL of warm (37 °C) human tubal fluid (HTF) solution and incubated at a 45° angle at 37 °C for 1 h. The supernatant was collected from the surface moving downwards, leaving several milliliters of HTF remaining above the seminal plasma. The collected sperm cells were centrifuged twice (2,000*g*, 5 min), with an HTF wash between. Finally, the remaining sperm pellet was flash-frozen in liquid nitrogen for storage at −80 °C.

We isolated motile sperm by swim-up assay for 19 men and extracted DNA from bulk semen for eight. High-molecular-weight DNA was extracted from motile or bulk sperm samples as follows. The sperm pellet was dissolved in RLT Plus Buffer and treated with proteinase K (to 200 µg mL^−1^) and TCEP (to 50 mM). After incubation for 30 min at room temperature, the lysate was centrifuged at maximum speed (>18,000*g*) for 2 min. The supernatant was added to 1,100 µL of isopropyl alcohol and inverted until visible DNA precipitate was formed. The precipitate was washed with 70% ethanol using a disposable inoculating needle to transfer the long DNA strands. After washes, the DNA was resuspended in TE buffer and incubated at 50 °C for 15 min, transferring to 37 °C or room temperature for an overnight incubation.

Blood DNA was extracted using the chemagic blood DNA kit on a Prime 8 instrument (Revvity). The quality of all genomic DNA was assessed using standard spectrophotometric measurements of 260/280 and 260/230 to ensure purity. Genomic DNA (5–10 µg per library, concentration calculated using Qubit fluorimetry) was sheared to 15–20 kb or, for degraded DNA, 10–15 kb. Libraries were size-selected on a PippinHT (lower cut-off 8–15 kb) and prepared with the SMRTbell prep kit 3.0 (PacBio). The Human Genome Sequencing Center at Baylor College of Medicine sequenced 28 blood and 28 sperm libraries on PacBio Revio instruments. Blood and sperm libraries used the same sequencing chemistry in 26 of 27 men. Median read N50 was 15.8 kb. Mean per-library autosomal depth was 72.6× in blood (range 40.1–156.7×) and 62.2× in sperm (36.6–155.5×). Blood and sperm from six men in the swim-up group were also sequenced on Oxford Nanopore PromethION (12 libraries).

### Repeat genotyping and analysis

#### Alignment and genotyping

Sperm and blood long reads were aligned to the GRCh38 no-alt analysis set (GCA_000001405.15) with pbmm2 (v1.13.1–v1.17.0) for PacBio and minimap2 v2.30 (map-ont preset) for ONT. Clair3 v1.0.10 was used for small variant calling, WhatsHap v1.7–v2.8 for phasing, and TRGT v4.0.0 (500-bp flanks) for genotyping the 1,784,804 Adotto v1.2.1 tandem repeats^26,27^.

#### Repeat catalogs

Adotto loci were selected for downstream analysis by overlapping with population-variable or long repeats from TRExplorer (length s.d. >0.5 units and 95th percentile >18 units across 256 HPRC genomes, respectively)^29^ or with the curated catalogs in Extended Data Fig. 1c. Further excluding loci with only homopolymer or dinucleotide motifs left 164,369 of 1,784,804 Adotto loci.

#### Repeat length and motif

Whole-region length was the length of the TRGT allele consensus with flanks removed. MotifScope^28^ cohort mode was run on the consensus and novel motifs were added to the catalog. Then, trgt-lps v0.10.0 was run to measure the longest uninterrupted run across these motifs per allele. The longest median pure run motif across individuals defined the dominant motif. Motif families comprised cyclic rotations and reverse complements of the shortest repeating unit.

TRGT-assigned reads with primary alignments, MAPQ ≥50 and two complete flanks were used for building a polished per-allele consensus. The most frequent tract sequence was used if shared by ≥2 reads. Otherwise, a read near the median length was selected and gaps unsupported by a majority of reads were removed. The pure block was the longest uninterrupted run for 3–10-bp motifs in the allele reference. Reads were aligned to this reference to isolate repeat variation within the pure run’s boundaries.

#### Haplotype instability index

The haplotype instability index (HII) was adapted from MosaicTR^54^. Given a pure block ≥50 bp, let uᵢ be the net number of motif copies gained or lost on read i. For n reads and c = round(median(u)), we defined pure-block HII = Σ|uᵢ − c|/n.

Candidate detection used whole-tract HII: the mean distance of each read from the allele median, rounded to the nearest whole unit of the dominant motif, with reads falling between whole units down-weighted to 0.1^54^. 95% intervals used 200 bootstrap resamples of reads; ΔHII = HII(sperm) − HII(blood).

#### Selection and calling

Alleles were paired across tissues within each man. For this, we required equal allele counts in both tissues at a man’s locus for pairing and used consensus length parsimony as a starting point.

At candidate changes, the tissue with the higher HII was re-assessed for allele separation. For two-allele loci, allele medians had to differ by ≥1 repeat unit and by the sum of their median absolute deviations. Read mixing excluded a locus when both clusters had ≥10 reads, ≥20% of one allele’s reads lay closer to the other median and reassignment to the nearer median reduced HII below 0.4, or when our bimodality score was >0.7 (maximum gap in repeat units × minority read fraction). Loci that failed these filters had repeat-spanning reads re-phased across tissues using phased variants carried on the same reads within 5 kb of either repeat boundary. This secondary route required ≥80% of reads to be phased.

The final pipeline ranked loci for review by pure-block HII and median repeat length differences. Alleles contributed to the instability ranking if |ΔHII| was ≥0.3 units and the higher HII was ≥0.3, or to the length ranking if the medians differed by ≥1 unit (Mann–Whitney P < 0.02). For each measure, the locus score was the sum of the three largest absolute differences across men, each capped at 5 units.

#### Review and final callset

Manual reviews compared whole-repeat length distributions of individual reads from matched blood and sperm alleles within each man. Equal numbers of reads per tissue were displayed side by side, with tissue labels randomized and locus identity, motif and candidate source concealed. Reviewers were watching for misalignment artifacts, outlier reads, miscut or mixed alleles, and a clear shift in median or allele distribution on a majority of reads. A locus passed if at least one man had an allele pair with a called difference. Unclear or ambiguous distributions were inspected in IGV before a final decision.

Earlier pipelines and read-level review identified 191 loci. These were reviewed alongside 200 other candidates from the final pipeline’s top 500 windows, and 50 decoys matched by pure length, motif size and number of measured pairs. Selected earlier loci were rechecked with tissue identity masked and prior callset membership known. Overall, 145 earlier loci, 34 new candidates and no decoys passed. New candidates were not added, having passed only one blinded review. The 145 tvTRs supported in both earlier and final review were kept, carrying forward 914 changes across 1,104 allele pairs.

#### Replicate and cross-platform comparisons

The caller was run in both directions on the dual sperm collections for calibration. On average there were 30.5 candidates (30 and 31 by orientation, 0.71 per 10,000 input pairs), at 34 distinct loci; 2 of 34 passed manual validation criteria. The 95th percentile of HII (0.637) and of absolute HII difference (0.668) across both collections defined preliminary technical floors. For changes in length, each collection was compared to blood at all discrete-labelled loci, with depth-matched draws from the collections supplying the reference distributions.

For ONT, reads underwent the same pure-segment analysis for each identified change region. Alleles were matched to HiFi by median-length rank (≥10 reads per tissue on both platforms). Per platform, the median sperm and blood HII difference across called alleles was calculated per man. Shift direction was compared between the two technologies tvTR changes, and stratified by PacBio HiFi shift size (1 to <2 or ≥2 units) (Extended Data Fig. 2b,e).

#### Tissue differences

Change rates were computed per allele pair by blood pure length (Fig. 2a). Instability at equal length compared called allele pairs with the same consensus length in both tissues against uncalled men at the same loci (Fig. 2b). For locus agreement, each man was scored as sperm- or blood-higher (Fig. 2c), and each tissue’s excess was the per-locus sum of sperm-minus-blood pure-block HII, with loci removed in order of effect size (Fig. 2d).

#### Bulk versus motile

For a call-free instability comparison of the groups, we compared sperm HII at every locus’s long allele to the mean of the same locus across other men, averaging for one value per man. Bulk and motile men were compared with locus fixed effects, with errors clustered by man and a bootstrap over men. Changes per man and calls per man before review were regressed on preparation and delivery batch (the second batch held eight bulk and two swim-up samples), adjusted for sequencing depth. Per-man median ΔHII at tvTRs was compared between groups by Mann–Whitney test.

#### Describing length changes

Blood was chosen as a baseline for length changes and we required both a discrete review label and a difference of ≥2 units between tissue modes.

For illustration and modeling, the change origins were simulated (4,000 draws per history and shift, 6% one-unit error in reads, matched depth). With blood fixed and k = 2, 4 or 8 units, sperm gained k units, a fraction k/J gained J = round(k/0.3) units, or each lineage accumulated single-unit steps (N ∼ Poisson(2k) per cell, p(+1) = 0.75 and p(−1) = 0.25) (Extended Data Fig. 5a).

The PacBio replicates and above simulation were used for discrete change characterization. Clean shifts were all pairs with the more unstable tissue HII ≤0.637 (replicate floor). Above this, bimodality score >0.57 × HII was what best separated subpopulation from stepwise shifts in the above simulation and was used to define subpopulation shifts (Extended Data Fig. 5e). Lineage sketches are illustrations of random walks matched to variance and mean shift of example loci shown (ADGRE2 in the father, son A and son B and chr1:54.5 Mb in M04, M11 and M22, respectively) (Fig. 3a,b; Extended Data Fig. 5c,d).

#### Recurrence

Recurrent tvTRs had ≥2 men with called changes. For the null, distribution of changes across 12 pure-length bins was used to simulate independent draws for each man’s change count. One-sided Poisson test was used to compare observed recurrent loci to the Poisson-binomial expectations, under the different cases shown (Extended Data Fig. 8b,c). Enrichment of intergenerational changes used Fisher exact tests against loci with no change (Extended Data Fig. 8d).

#### HPRC lengths

Overlapping TRExplorer regions were grouped by canonical motif, and the region with the longest uninterrupted motif was kept to define the region. Our changes’ percentiles were calculated for loci with the same repeat and ≥20 HPRC alleles. Bimodal HPRC distributions were called by Otsu split (Ashman’s D ≥3). Variable loci had a 95th-percentile HPRC length >18 units, purity >0.85 and mappability >0.10 (Extended Data Fig. 6a,b; Fig. 4f).

#### Age trends

Pure-block HII and length differences per individual were regressed separately with locus and batch fixed effects. Published age associations at 17 loci found in the UK Biobank were used for age trends^17^.

#### Determinants of change

Change probability was modelled with a two-part logistic model (locus susceptibility and a given allele change), fitted by expectation–maximization with ridge penalties. The allele portion consisted of blood pure length. The locus part: unit length ≥7 bp, motif class (homopurine A-rich, homopurine G-rich, AT-rich, G-run or CNG hairpin), exact motif in place of motif class, HPRC median and 99th-percentile length, callability (share of pairs passing QC and sperm read depth) and sequence context (non-pure sequence and flank GC content). Composition, transcription strand, testis-to-blood expression (GENCODE v39, GTEx v10) and genomic annotations were tested on their own (Extended Data Fig. 2f).

Discovery curve is a fitted Michaelis–Menten function anchored at 145 loci in 27 men, with tvTRs counted as men were added in 1,000 random orders. Population forecasts used locus susceptibility and measured HPRC allele lengths, and depth analyses used 20 subsamples at each depth from 20% to 100% of observed coverage (Extended Data Fig. 7d,e).

#### Paternal transmission

Only repeats which could be uniquely phased to the paternal side through local phasing or TR length were considered for de novo TRs. At these candidates, each son’s blood read lengths were compared separately with his father’s blood and sperm (Mann–Whitney test, ≥3 reads per sample), with loci where P ≤ 4.19 × 10⁻⁵ and an absolute mean difference >0.8 chosen as candidates for manual review. In review, unique phasing was confirmed and attribution of the change to the repeat of interest was verified in IGV.

#### CEPH-1463 pedigree

Published de novo changes from^6^ (Supplementary Table 10) were matched to cohort loci within 50bp. Recurrent pedigree loci were the 32 loci of Supplementary Table 11 of ref. 6. Of these, 26 are in our catalog (the other six: four dinucleotide, two not HPRC-variable). Expected overlap summed the tvTR rate of catalog regions matched on motif-length class, pure length and HPRC variability (one-sided Poisson-binomial test; Extended Data Fig. 7b). A catalogued locus without a call counted as sperm-unstable when any man’s sperm HII exceeded the replicate floor (0.637). Because pure blocks require 3–10-bp units, recurrent loci in Supplementary Table 10 of ref. 6 with a longest listed unit ≥7 bp, in our catalog and not called (17 loci), were tested on read lengths: per man and allele, the share of reads ≥0.8 unit from his blood median, compared between sperm and blood by GEE clustered by man (Extended Data Fig. 7c). The 31 uncalled recurrent loci with units <7 bp were not tested, as one- or two-unit changes cannot be told from sequencing error on read lengths alone. Other analyses used alignments of 21 pedigree members (AWS Open Data, s3://platinum-pedigree-data/; ENA PRJEB86317)^6^.

Change probabilities were estimated from the seven closest cohort alleles. The excess fraction of sperm-minus-blood reads ≥1 unit from the modal length was used for estimation. Per-locus expectations were calculated and summed across children for each of the fathers (95% intervals from 1,000 bootstrap resamples of cohort men) (Fig. 4b). Predictions used the 16 of the 17 recurrent tvTRs with CEPH-1463 genotypes.

#### Annotation enrichments

The 164,369-region catalog was used as background for two-sided Fisher exact tests. The matched Mantel–Haenszel odds ratios were stratified by pure-length decile and motif size. Additionally, disease-associated repeats (STRchive^15^; autism^34^; schizophrenia)^35^ were stratified by HPRC length variability^29^. All of Us variability is the top 0.1% of the pure-length variability index^31^.

For GAA behavior analysis, log HII was regressed on log length at all non-disease GAA repeats ≥45 units, separately for each tissue. Sperm-minus-blood length shift was regressed on blood pure length. At disease loci, allele pairs below the intermediate threshold were compared with non-disease pairs of the same motif and pure length (±0.5 units, up to ±8 units until ≥30 pairs from ≥5 loci were found); expected HII was the mean of these matched pairs (Extended Data Fig. 9a).

#### Methylation and S1-END-seq

CpG methylation was estimated from repeat-spanning HiFi reads, within the repeat and in 100-bp bins extending 5 kb on either side. Control loci were matched by motif family, pure length and CpG density. At loci with ≥6 heterozygous men, we subtracted short-allele from long-allele methylation within 1 kb of the repeat in each tissue. The sperm-minus-blood difference was regressed on the allele length difference through the origin. At candidate loci with sperm specific effects, each allele’s haplotype was rebuilt from SNPs within 8 kb, so that haplotype and length could be compared: testing how much each explains (R²) and whether length still matters with haplotype held fixed.

For S1-END-seq in five colon cancer cell lines (GSE203632, hg19), each repeat was scored by the maximum strand-specific count in 200-bp windows at its boundaries. A repeat scored positive in a library if its count exceeded the 99th percentile in windows displaced by 3 kb. A locus was S1-positive if ≥3 lines each showed this signal in at least two-thirds of their libraries^14^. Among repeats with ≥47 pure bp, the expected number of S1-positive tvTRs was calculated from background rates within motif classes and pure-length quintiles.

#### Statistics

Unless otherwise specified, two-sided tests and 95% intervals of 2,000 bootstrap loci resamples were used. Across men comparisons resampled men. Proportions used Wilson intervals or exact binomial intervals at zero. Regressions across men used HC3 standard errors. B-H adjustment was applied separately across annotation tests and methylation loci. Bonferroni correction was used for the 17 long-motif CEPH loci (Extended Data Fig. 7c). Analyses used Python 3.12.12, SciPy 1.17.0, statsmodels 0.14.6, pysam 0.23.3 and bedtools 2.31.1, MotifScope v1.0.0.

### LLM use

Anthropic Claude (Opus versions 5 and 5.5) assisted in exploratory script generation for human-defined questions, methods refinement and usability improvements, as well as in figure generation from result summary statistics. This tool was in an environment separated from the study data and in a generation-only manner, with code reviewed by a human. Anthropic Claude also assisted in ensuring consistency in numbers between the text and figures. The authors take full responsibility for all results and claims in the manuscript.

## Code availability

The calling pipeline and figure analysis code will be made available on GitHub.

## Data availability

Data will be made available under NCBI dbGaP accession phs005103.v1. External resources included TRExplorer v2.0 (HPRC256), CEPH-1463 pedigree changes^6^; CEPH-1463 alignments (ENA PRJEB86317), All of Us pure-length variability^31^, STRchive v2.26.1, GENCODE v39 basic annotation, GTEx v10 gene median expression and S1-END-seq (GEO GSE203632).

## Acknowledgements

This work was supported by National Institutes of Health (NIH) R00HG011467 and Cancer Prevention and Research Institute of Texas (CPRIT) RR230040 to G.S.E. Y.F. and F.J.S. were supported by NIH 5UH3NS132105. S.T. was supported by NIH R01HD121569. We thank Adam English for help with the Adotto TR catalog.

## Author contributions

G.S.E. conceived the project. G.S.E., J.D.H., S.T., M.L.A.H., M.L.E., M.P.S. and F.J.S. supervised research. G.S.E., L.F., C.J.A., Y.F., E.D., S.D., B.D. and M.L.A.H. analysed data.

C.J.A., Y.F., K.K.W., L.R., A.P.L., A.J.W., I.L., M.V.Q., T.C., J.R. and T.X.G. conducted wet lab experiments. G.S.E., L.F. and C.J.A. wrote the manuscript with input from all the authors.

## Additional information

Supplementary Information is available for this paper. Correspondence and requests for materials should be addressed to Graham S. Erwin or Fritz J. Sedlazeck.

## Extended Data

**Extended Data Fig. 1.**
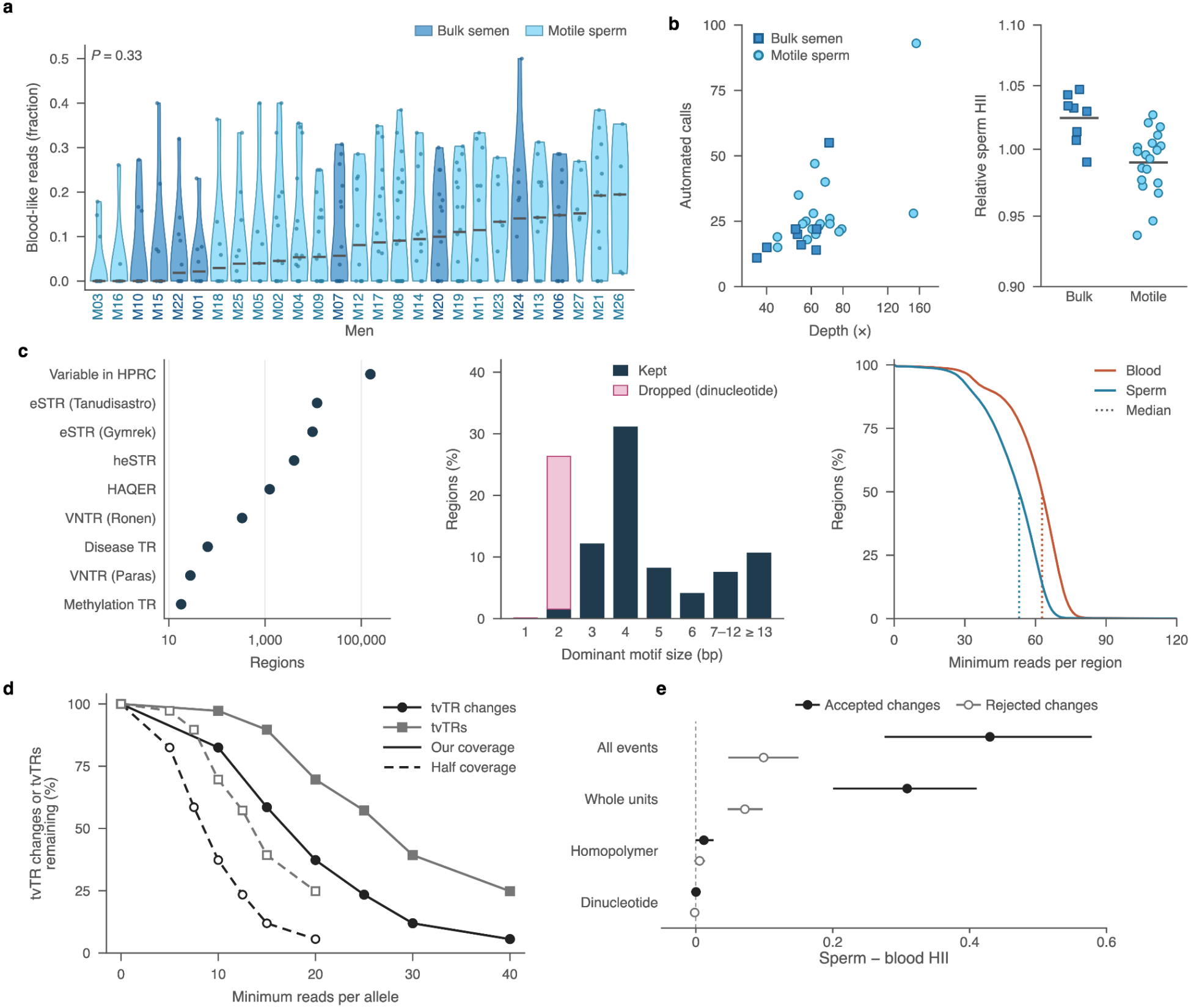
Callset and cohort characterization. **a**, Fraction of sperm reads within one repeat unit of the paired blood median at discrete shifts of ≥2 units. Bulk semen (dark blue): 8 men, 88 discrete changes; motile sperm (light blue): 19 men, 220 discrete changes. The bar displays the median; *P* = 0.33, two-sided Mann-Whitney test on per-man medians. **b**, Left: bulk semen (dark blue) and motile sperm (light blue) depth-dependent calls before review. Right: Sperm TR HII relative to the locus mean over callset-independent loci (*n* = 151,900). **c**, Left: sources of population-variable and candidate functionally associated TR loci included in final analysis subset. HPRC, Human Pangenome Reference Consortium^29^; eSTR, expression STRs^55^; heSTR, human-specific expanded STRs^56^; HAQER, Human Ancestor Quickly Evolved Regions^57^; VNTR, variable number tandem repeat. Middle: Regions included in the final set by dominant motif size. Right: Coverage distribution across regions of the final set. **d**, tvTRs and tvTR changes remaining by coverage cutoffs. **e**, Sperm − blood pure-block HII of changing alleles by event type. Filled and open points represent calls accepted or rejected after manual review, respectively. Dots represent means, and error bar is 95% CI, bootstrapped over loci.

**Extended Data Fig. 2.**
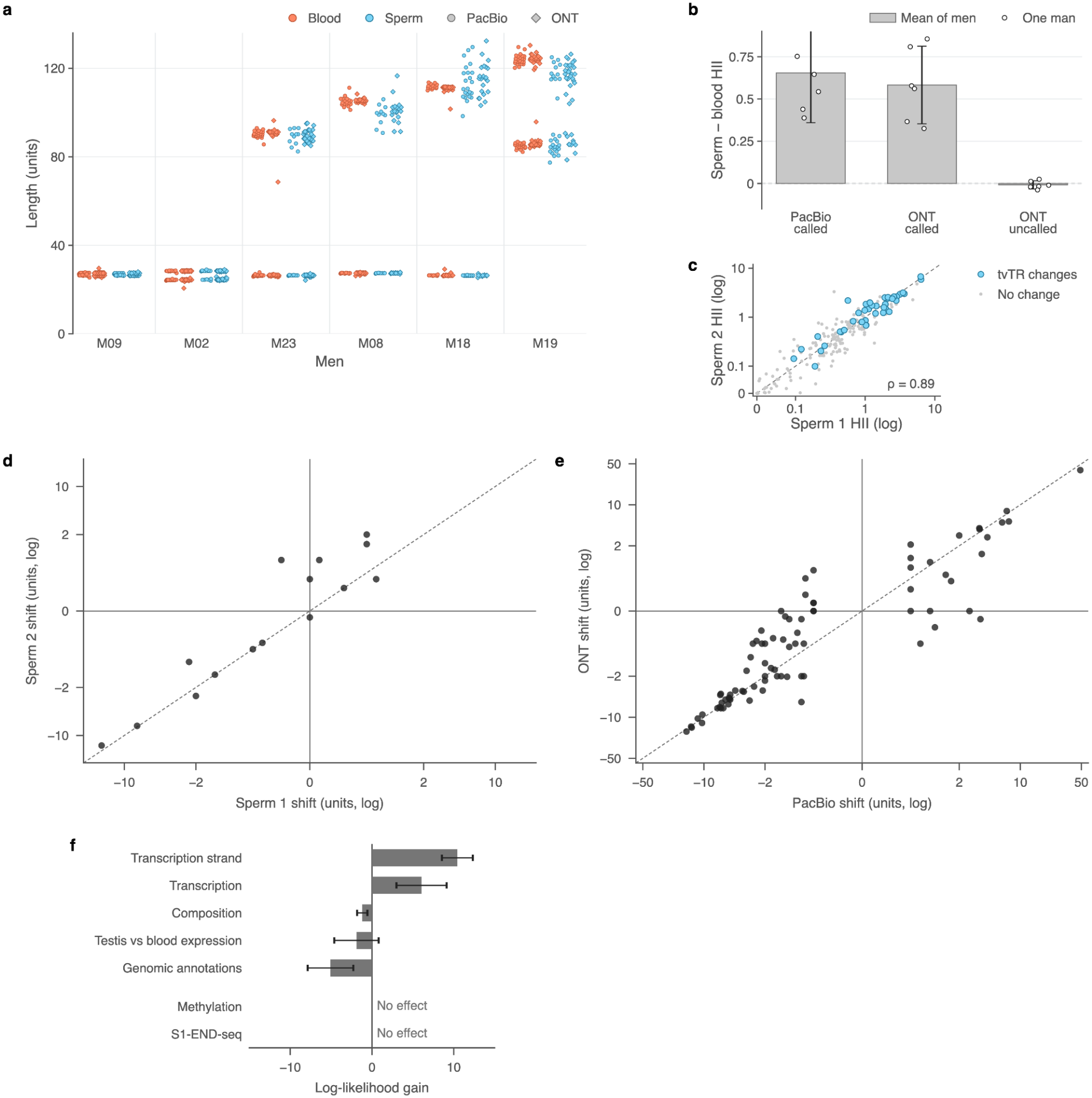
Sequencing platform verification. **a**, Comparison of Pacific Biosciences (PacBio) and Oxford Nanopore Technologies (ONT) reads at the AAACC repeat at Chr1:54.51 Mb. **b**, PacBio and ONT detection of mean HII difference (sperm − blood HII) at called allele pairs (177 pairs, 76 loci) and uncalled allele pairs (2,301 pairs, 242 loci). Error bars represent 95% t-interval. **c**,**d**, Agreement of independent sperm collection, processing, and sequencing of M26. HII agreement (**c**), ρ = 0.89, Spearman correlation over tvTRs. Consensus length shift in repeat units (**d**), ρ = 0.90, Spearman correlation over tvTRs with a discrete change. **e**, Agreement of PacBio and ONT on discrete change size and direction for tvTRs with changes ≥2 units. **f**, Additional predictors of tissue-specific changes as held-out log-likelihood gain (see Fig. 1e). Error bars represent standard deviation.

**Extended Data Fig. 3.**
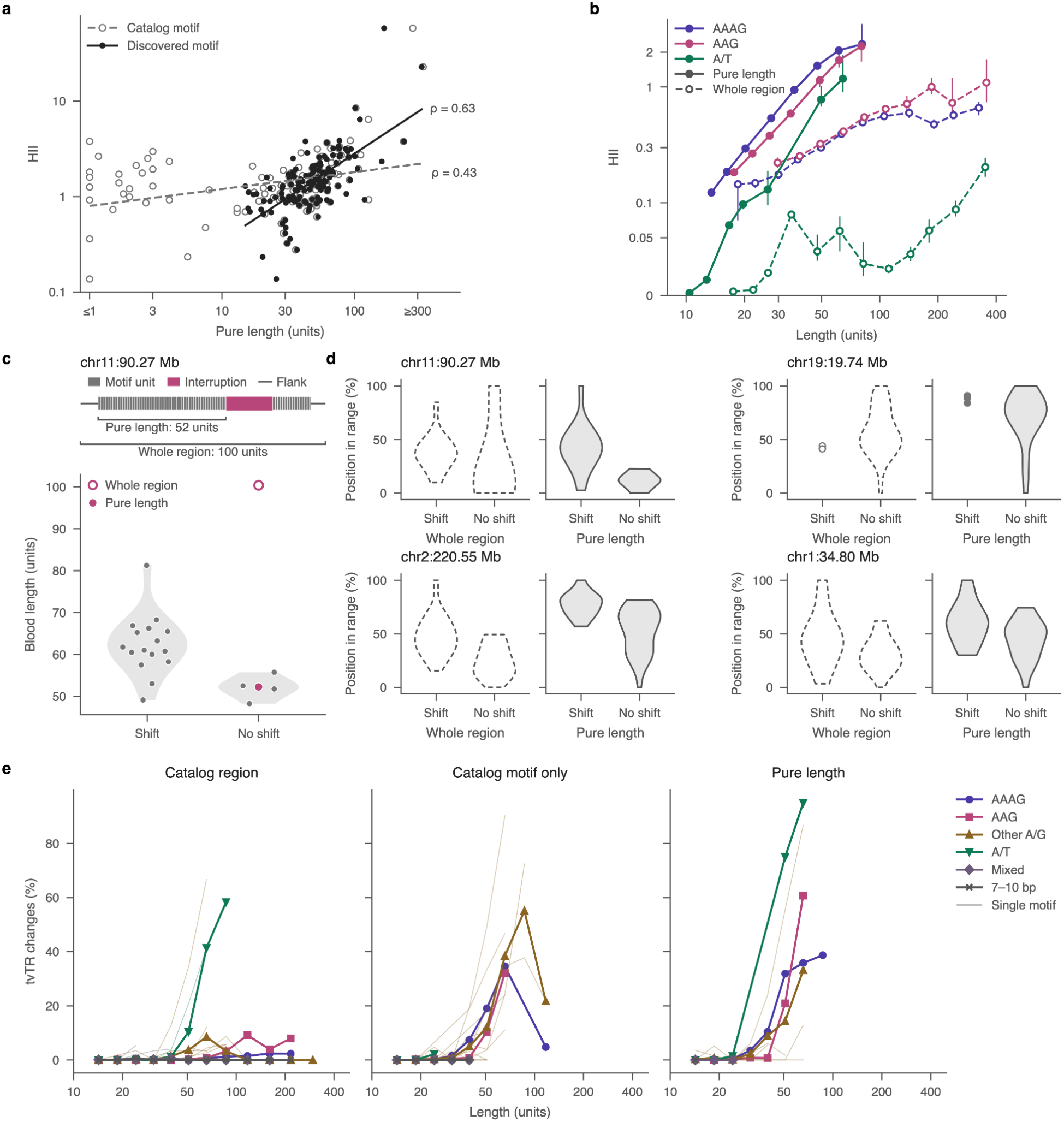
Instability predictions require pure length and motif discovery. **a**, Motif discovery recovery of HII-length correlation. Lines fit with least squares; ρ, Spearman correlation. **b**, The relationship between HII (two-tissue mean) and blood allele length, stratified across motif, for pure length (solid) and whole region (dashed). Error bars represent 95% CI, Poisson bootstrap over loci. **c**, Top: An interruption (magenta) in the AAGG allele at chr11:90.27 Mb. Bottom: blood length of alleles with (*n* = 16) and without (*n* = 5) a called shift. Shaded region is smoothed violin of pure lengths. **d**, Four loci with an interrupted allele (chr11:90.27 Mb (AAGG), chr19:19.74 Mb (TTCCT), chr2:220.55 Mb (TTC), chr1:34.80 Mb (GGTTT)). Allele position in each ruler’s range (0%, shortest; 100%, longest), whole region (dashed) or pure length (solid), alleles with or without a called shift. **e**, Proportion of allele pair changes called with different region purity standards, stratified by motif. Thin lines represent single motifs binned together in other A/G (brown) or A/T (green) motif classes.

**Extended Data Fig. 4.**
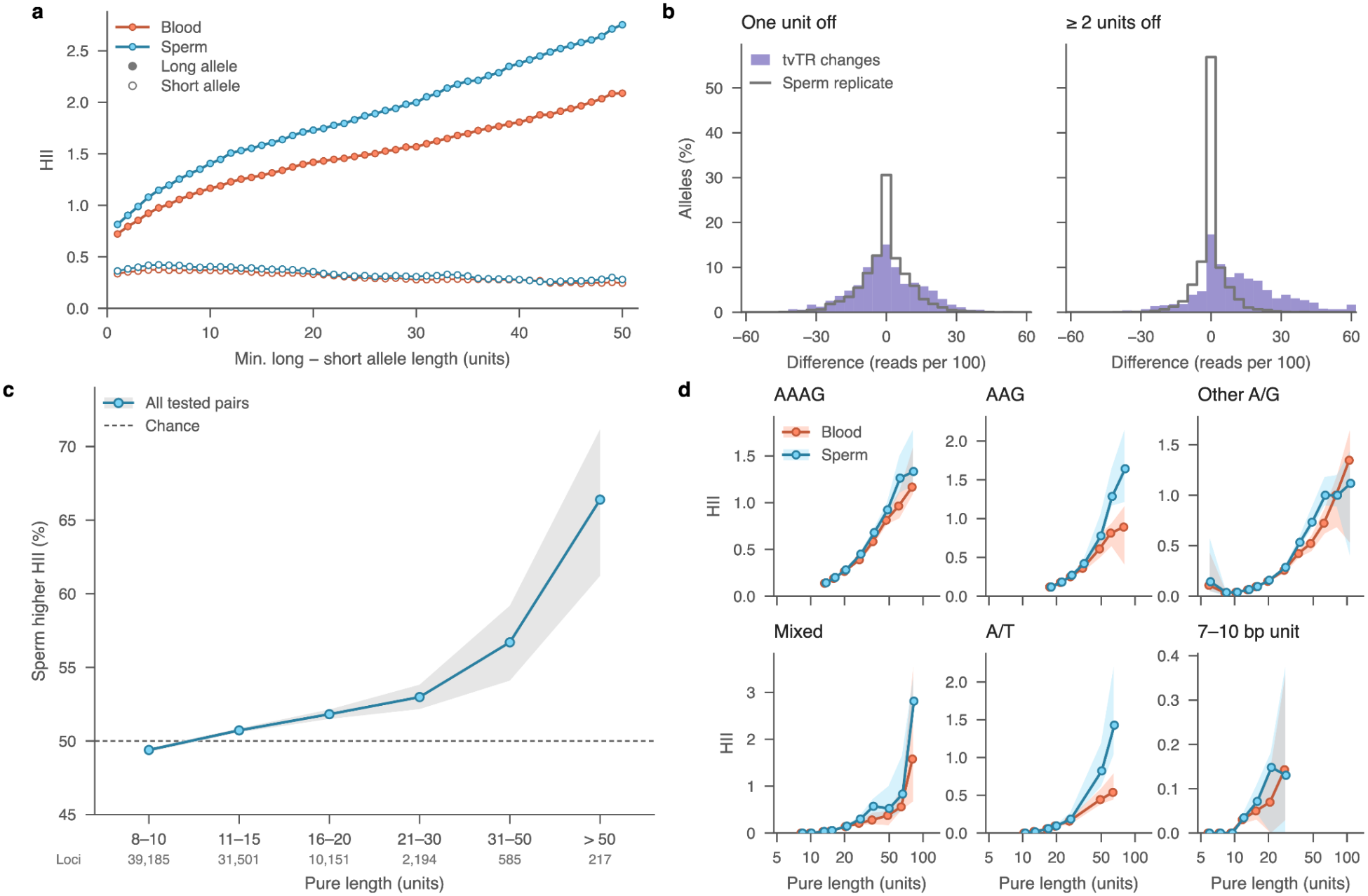
Sperm TR instability consistently rises above blood. **a**, Mean whole-region HII of the long (filled) and short (open) allele of the same sample at the same locus against the minimum long -short allele length difference. **b**, Per-allele sperm − blood difference in the proportion of reads one unit (left) or ≥ 2 units (right) from the allele’s mode, comparing changing pairs with M26’s two sperm collections sub-sampled to the same depth. **c**, Proportion of allele pairs with higher HII in sperm, binned by blood allele pure length, across all eligible pairs genome-wide (4.58 million pairs, 27 men; called loci retained). The shaded band is 95% CI (bootstrap over loci). **d**, Whole-unit pure-block HII (median over alleles) by pure-block length across motif classes. The shaded band is 95% CI, bootstrap over loci.

**Extended Data Fig. 5.**
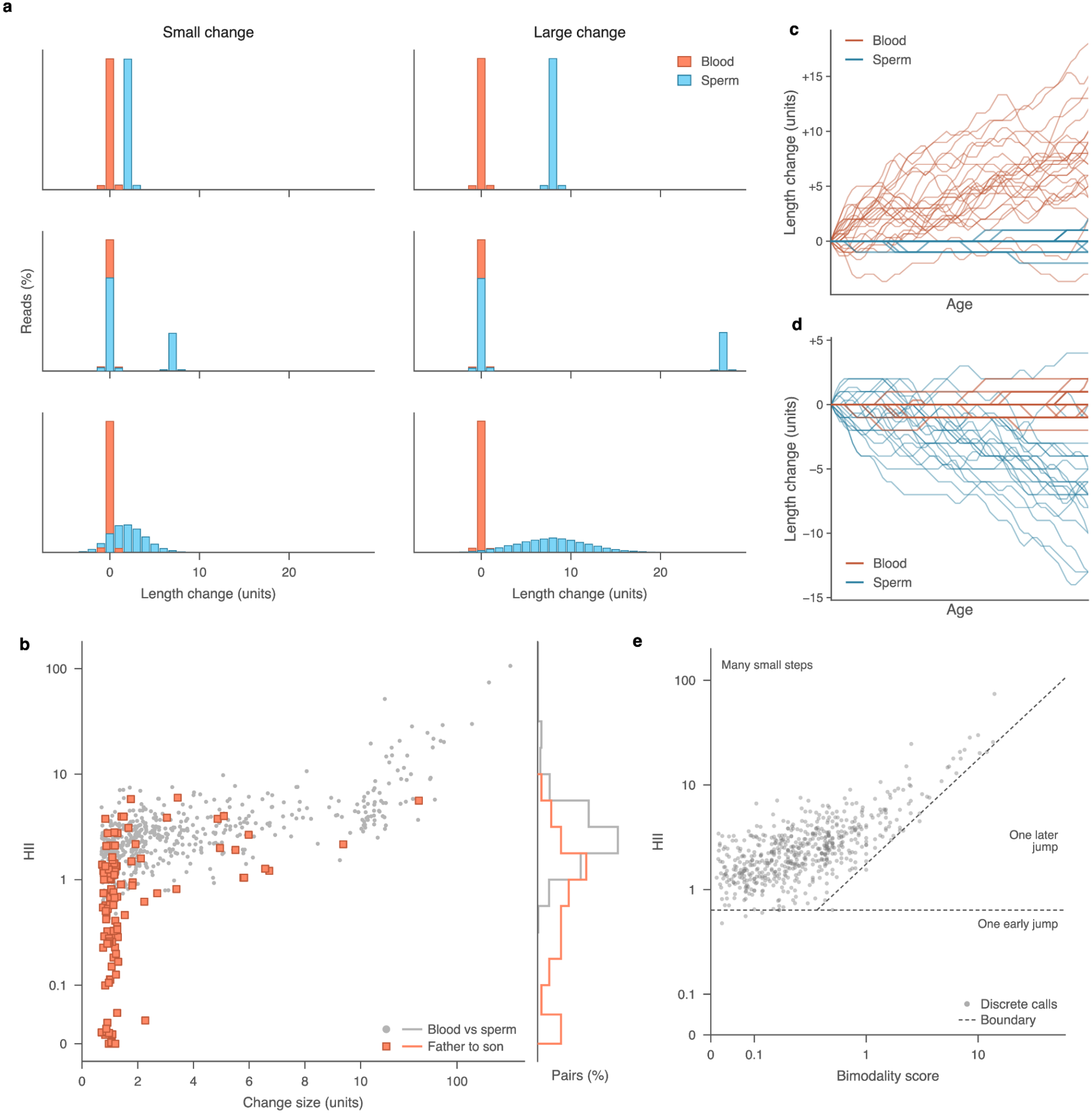
Stepwise model of changes between blood and sperm. **a**, Models of change origin. Top: one change in early lineage; middle: one change, later in lineage; bottom: many small steps throughout time. **b**, Frequency of discrete shifts (change size) with instability. Dots represent within-man blood–sperm differences of ≥ 1 unit (grey) or a father-to-son difference on the transmitted allele (orange). Only the father-to-son shifts contain clean whole-unit jumps. **c**,**d**, Simulated distribution of lengths for a blood-moving (c) and sperm-moving (d) locus. **e**, Bimodality (largest gap in sorted reads × share of reads beyond it) of higher HII in an allele pair. Each point represents one allele pair with a discrete change (*n* = 581).

**Extended Data Fig. 6.**
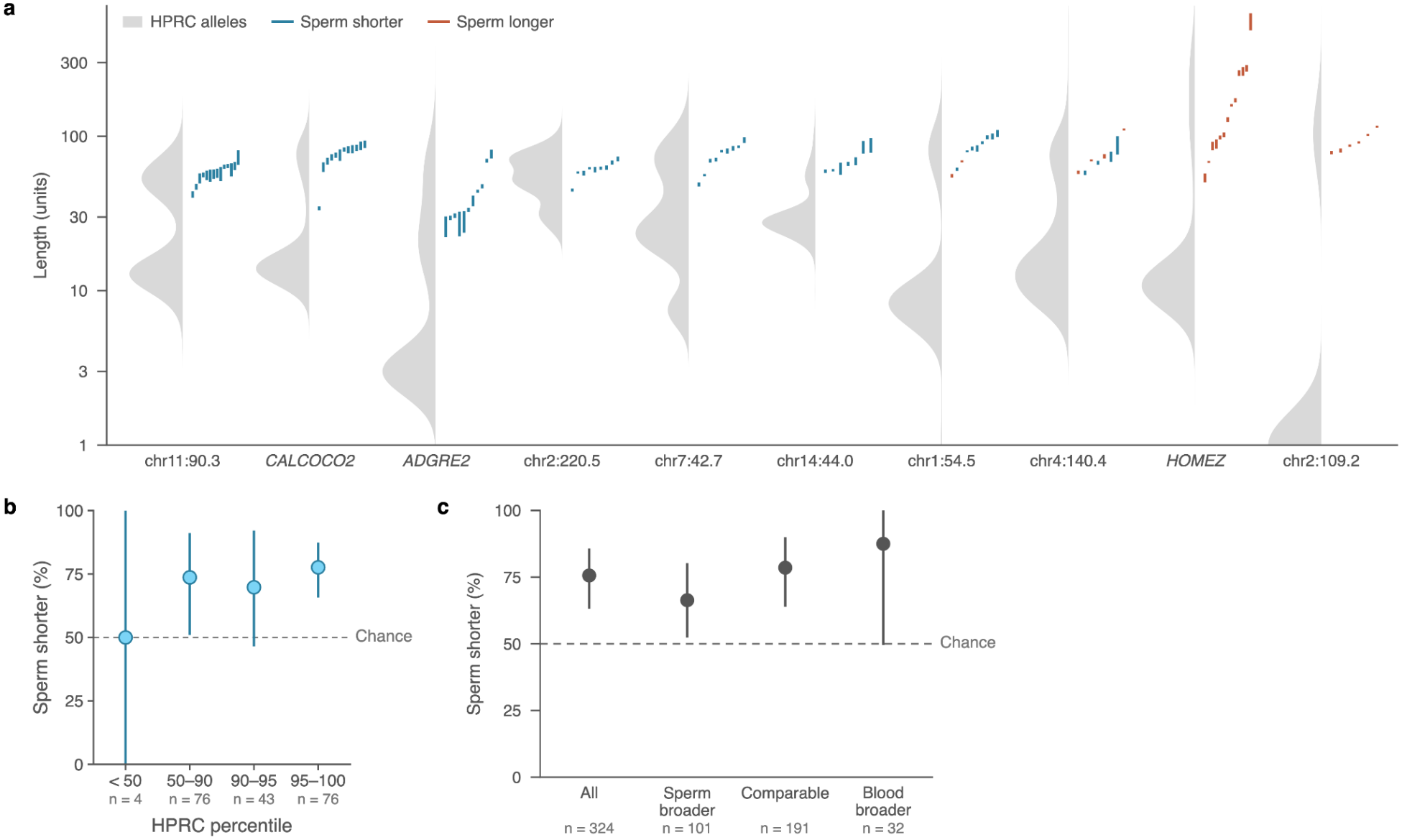
Bias toward shorter TR length in sperm relative to blood. **a**, Allele pair changes per man (bars) compared to reference allele lengths (HPRC, grey violins). Pairs with a shorter sperm allele (blue) outnumber those with a shorter blood allele (red) at the ten loci with the most changes in length. Loci ordered by the share of men with sperm allele shorter than blood from left (14/14) to right (0/6). **b**,**c**, Proportion of changes with a shorter sperm allele than in blood, binned by HPRC length percentile of the blood allele (**b**) or HII discrepancy between tissues (**c**). Broader tissue is defined as the tissue with an allele’s HII at least 2x larger and at least 0.668 higher than the paired allele.

**Extended Data Fig. 7.**
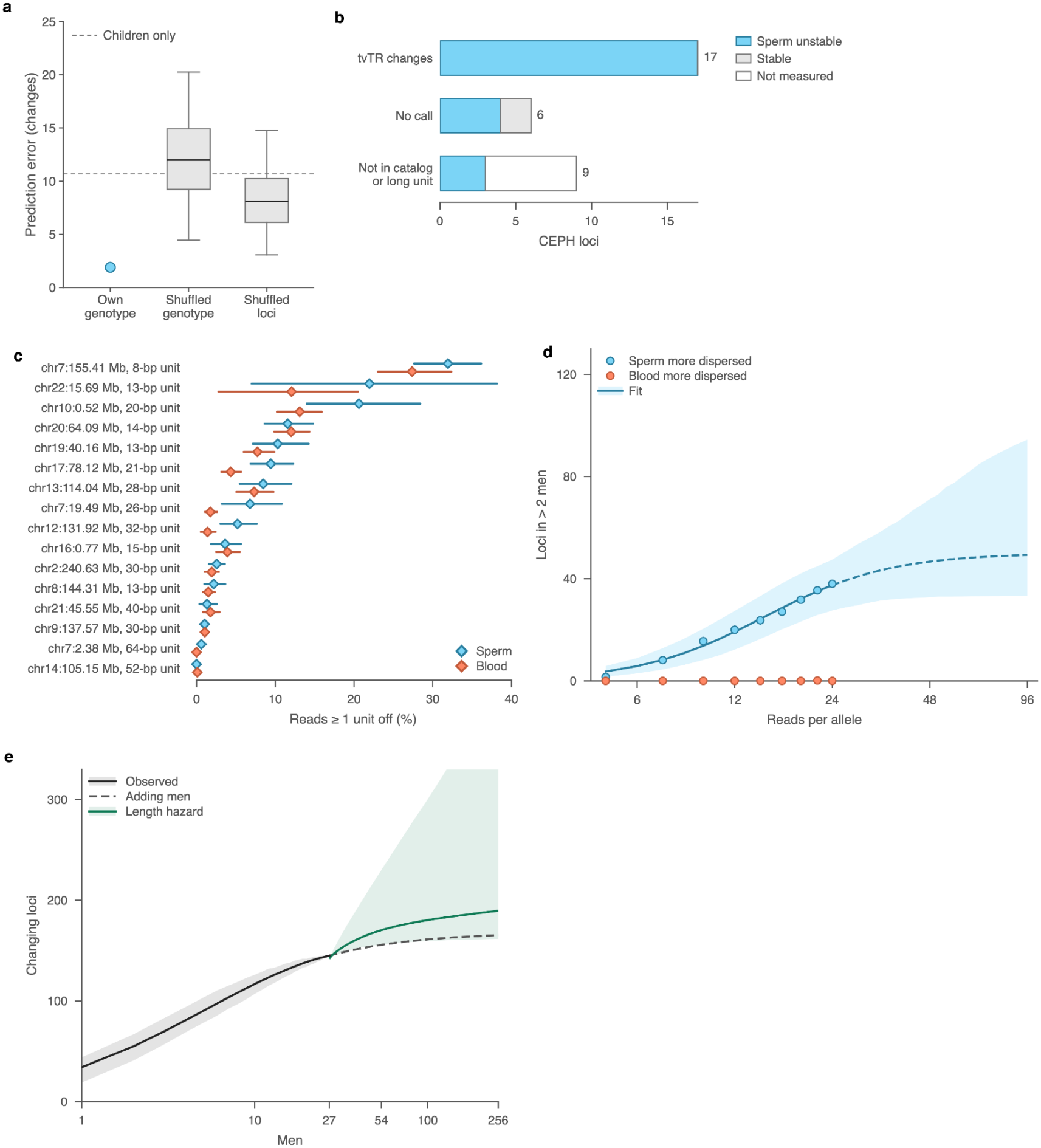
Resolving limitations of our cohort. **a**, Prediction error of sperm TR changes for prediction of CEPH pedigree transmissions (see Fig. 4b). The dot shows error of the analysis presented in Fig. 4b. Error for shuffled genotypes and shuffled loci (20,000 shuffles each) are shown as box (bold line as median, box as interquartile range) and whisker (2.5th and 97.5th percentile). **b**, CEPH K1463 recurrent transmissions^6^ (n=32) overlap with sperm TR instability. Most recurrently mutating loci (17) overlap with instability in at least 1 man of our cohort (blue), though some (9) loci were not in our catalog or had a long motif (3 sperm unstable, 6 not measured). Six had no call (4 with sperm instability in a few men, 2 stable; grey). **c**, Reads off consensus for long-unit (≥7 bp) recurrent loci (17 tested, 16 drawn). Error bars are 95% CI, bootstrap over men. **d**, Predicted effect of increased depth on locus recurrence. Loci where more than 2 men carry an allele pair that passed a fixed test (two-sided Mann–Whitney on read dispersion, *P* < 0.005; 145 tvTRs, 7,043 pairs), against median sperm reads per allele (median depth of 24 across the cohort). Lower depth estimates obtained by sub-sampling the reads. The fit line estimates the effect of deeper sequencing given this sub-sampling. **e**, Predicted effect of a larger cohort on tvTR discovery. Michaelis-Menten fit (dashed) and length hazard (green).

**Extended Data Fig. 8.**
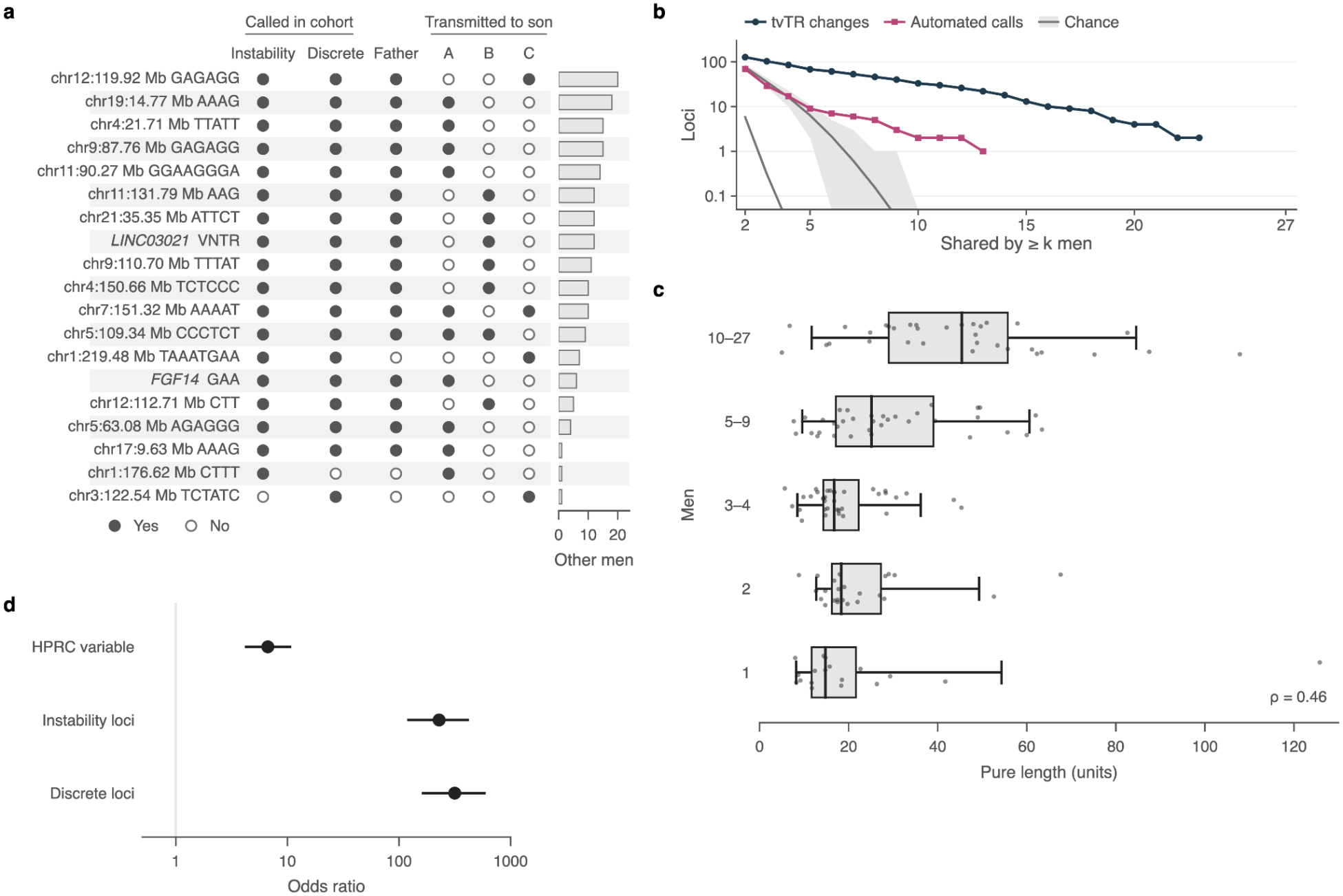
Recurrence of tvTR changes across the cohort coincides with intergenerational changes. **a**, Loci (*n* = 19) where a discrete or instability change occurs between the father and one of his sons, sorted by recurrence in other men. **b**, Recurrence of called tvTR changes: after review (dark blue), before review (magenta), based on chance in tvTRs (grey, with band of 95% CI). **c**, Pure length of tvTRs binned by number of men with a change. The thick bar is the median, the box represents the interquartile range, and the whiskers are 5th-95th percentile lengths. Spearman ρ = 0.46 (95% CI 0.29–0.59, bootstrap over loci). **d**, Intergenerational changes (*n* = 87 loci) enrichment in the cohort’s change tvTRs against background (60,547 loci with no changes), separated by change type. Error bars represent exact conditional 95% CI.

**Extended Data Fig. 9.**
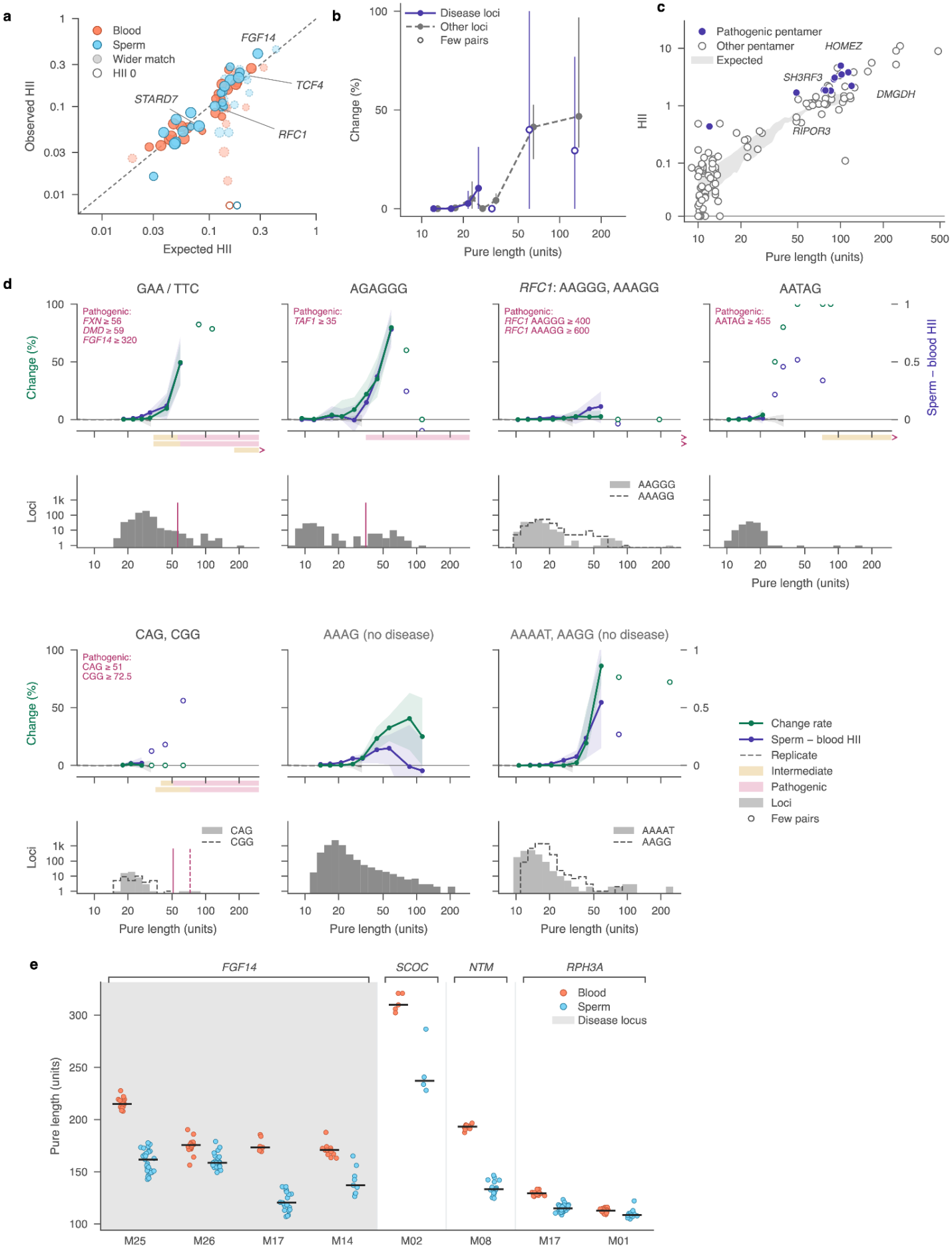
Motif governs TR behavior more than disease association. **a**, HII of disease loci below pathogenic length, across tissues. Dot size corresponds to the number of pairs with measurable HII at each locus. At loci with too few matched-length non-disease pairs, the length window used for expectation was widened (pale). **b,** Proportion of loci that are tvTRs with length by locus-level disease association^15^; open circles are bins with <20 allele pairs or <5 loci; bars are 95% CI, bootstrap over loci. **c**, Pentamer motif HII correlation with length and pathogenicity (dark blue)^15^. Grey shading indicates expected HII vs length at non-disease loci over pentamer compositions. **d**, Top: Proportion of changes (green) or instability difference (dark blue) as a function of length across motif classes. Confidence interval 95%, bootstrapped over loci. Open dots indicate <20 pairs or <5 loci at that length. Bars below the x-axis indicate intermediate (yellow) and pathogenic (red) thresholds at disease loci of a given motif. Bottom: Distribution of loci by longest pure tract of each motif in blood. **e,** Reads of the eight longest GAA tvTR changes on the pure-length axis, blood and sperm; black bar, median; disease locus (*FGF14*) shaded grey.

**Extended Data Fig. 10.**
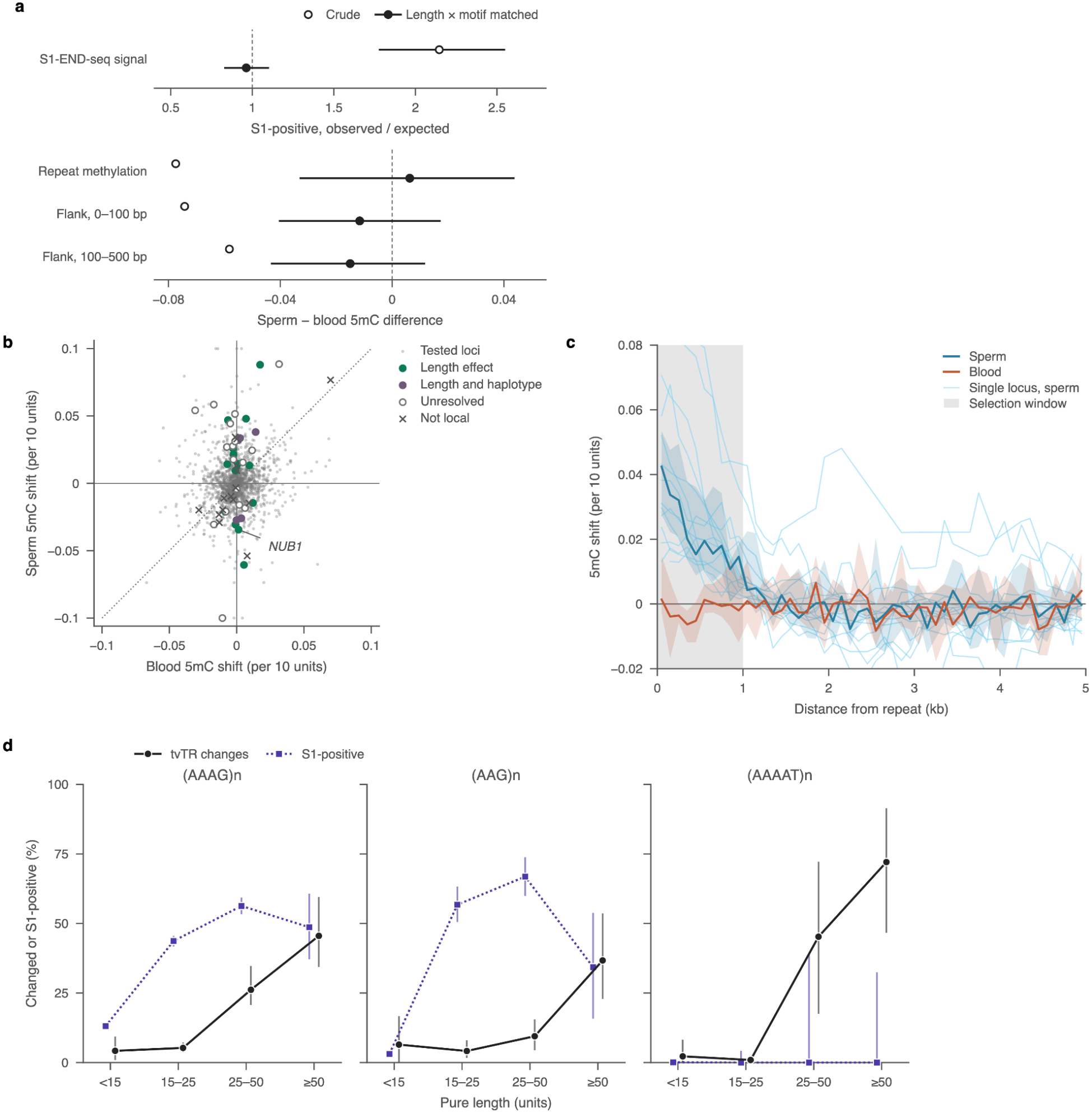
DNA methylation and ssDNA signals do not resolve which repeats change. **a**, Effect of S1-END-seq and methylation on change frequency. Error bars are 95% CI. Dashed lines represent no difference in signal at tvTRs. 5mC density was also matched on CpG density. **b**, Within-man length effect (longer - shorter allele, per 10 repeat units) on 5mC in blood and sperm. Local sperm effect classes are marked by color. **c**, Length effect on 5mC in sperm, as reported in **b**, against distance from the repeat. Thin lines represent single loci that make up the thick lines. Confidence band is the 95% CI, bootstrapped over loci. **d**, Alleles with tvTR changes (black) or S1-positive signal (purple)^14^. S1-END-seq data from cell lines SW620 and SW837.

